# Whole-genome sequencing in a diverse US cohort expands the genetic architecture of alcohol use disorder

**DOI:** 10.64898/2026.12.08.26369971

**Authors:** Masoud Edizadeh, Saeed Farajzadeh Valilou, Madhurbain Singh, Roseann E. Peterson, Bradley Todd Webb, Silviu-Alin Bacanu, Kenneth S. Kendler, Tan Hoang Nguyen, Brien P. Riley

**Affiliations:** Virginia Institute for Psychiatric and Behavioral Genetics, Virginia Commonwealth University, Richmond, VA, USA; Department of Cellular, Molecular, and Genetic Medicine, Virginia Commonwealth University, Richmond, VA, USA; Social, Genetic and Developmental Psychiatry Centre, Institute of Psychiatry, Psychology and Neuroscience, King’s College London, London, UK; Department of Psychiatry and Behavioral Sciences, State University of New York Downstate Health Sciences University, Brooklyn, NY, USA; Department of Population Health Sciences, Geisinger, Danville, PA, USA; Department of Psychiatry, Virginia Commonwealth University, Richmond, VA, USA

## Abstract

Alcohol use disorder (AUD) is a phenotype largely driven by behaviour: persistent, uncontrolled drinking despite harm. We analysed whole-genome sequence and electronic health record (EHR) data from 452,304 All of Us (AoU) participants and meta-analysed them with the results of the largest published genome-wide association study (GWAS) of AUD and problematic alcohol use (PAU). EHR-derived AUD in AoU was genetically almost identical to AUD in that study (r_g_ = 0.93), with the same effect direction at 77 of 81 reported lead variants. AUD in AoU correlated more strongly with lower cognitive performance, lower educational attainment and ADHD, and less strongly with alcohol consumption. Within AoU, we identified two associations confined to non-European-like ancestry groups: *FNBP1* in African-like ancestry, and *IFIH1*/*GCA* in admixed American-like ancestry. The meta-analysis identified 87 loci in European-like ancestry (N = 1,028,161) and 103 cross-ancestry loci (N = 1,337,442; 23% non-European-like ancestry), including 36 loci not previously reported in that study: 29 of these are entirely new for AUD, of which 17 share a signal with alcohol consumption or other substance use traits. Heritability was enriched in neuronal genes and postsynaptic gene sets. Ancestry-specific fine-mapping resolved 15 signals to single variants. We prioritised genes for 78 of 93 credible sets in European-like ancestry, including high-confidence genes at five new loci: *ACTN2*, *MARCHF1*, *NRP1*, *NRXN3* and *SPATS2L*.

## Introduction

Alcohol use disorder (AUD) is diagnosed largely from behaviour, such as loss of control over drinking and continued use despite harm^1^. It affects about one in ten people aged 12 or older in the United States each year and is a leading contributor to preventable mortality^2,3^. Heavy drinking is associated with lower brain volume, hippocampal atrophy and dementia^4–6^. Twin and adoption studies estimate the heritability (h^2^) of AUD at approximately 50%^7^. Genome-wide association studies (GWAS) of AUD and problematic alcohol use (PAU) have grown from tens of thousands to more than one million participants and now implicate more than one hundred loci^8–12^. PAU combines AUD with the Alcohol Use Disorders Identification Test-Problems subscale (AUDIT-P). The largest of these, the multi-ancestry PAU study of the Million Veteran Program (MVP) and partner cohorts (hereafter PAU2), reported 110 independent risk variants for PAU, of which a subset reached genome-wide significance (GWS) for AUD alone^11^. Apart from a few coding variants in alcohol-metabolising enzymes, notably *ADH1B* rs1229984 and *ALDH2* rs671, the causal variants and genes at most of these loci remain unknown.

Three features of the current evidence limit its interpretation and generalisability. First, discovery samples remain predominantly of European ancestry: in PAU2, non-European samples contributed less than a quarter of the effective sample size, and admixed American and South Asian sub-samples were limited^11^. Second, the large cohorts were genotyped on arrays and imputed, which incompletely captures rare variants, ancestry-specific variants and short insertions and deletions. Third, the evidence comes mainly from two large biobanks, MVP and UK Biobank (UKB), and no large independent sample has been available to test whether published loci replicate^10–12^.

The All of Us Research Program (AoU) is building a cohort of one million or more US participants linked to electronic health records (EHR) and short-read whole-genome sequencing (WGS), with an emphasis on groups under-represented in biomedical research^13,14^. The Controlled Tier v9 release provides WGS for more than half a million participants. However, leveraging this sequencing resource requires careful phenotype curation because accurate definition of AUD cases and controls from EHR is challenging: AUD is underdiagnosed and unevenly documented across participants and health systems, so controls can include undiagnosed cases^15,16^.

Here, we report a GWAS of AUD across five AoU ancestry groups defined by genetic similarity to reference samples: European-like (EUR), African-like (AFR), admixed American-like (AMR), East Asian-like (EAS) and South Asian-like (SAS), using ancestry-specific quality control of WGS data. We assess the replication of published PAU2 lead variants in AoU and meta-analyse AoU and PAU2 summary statistics within and across ancestry groups. We also estimate SNP heritability (h²_SNP_) and genetic correlations (r_g_) within and between ancestries and with other traits. Finally, we fine-map associated loci using in-sample AoU LD, prioritise genes for fine-mapped signals, analyse enriched pathways, and test aggregated rare coding variants at the gene level within and across ancestry groups.

## Results

### Study design and cohort

The analysis included 452,304 AoU participants with WGS and EHR data: 30,569 AUD cases and 421,735 controls in five genetically inferred ancestry groups (Methods, Table 1, Fig. 1, Supplementary Fig. 1). Cases had at least one EHR diagnosis of AUD or an alcohol-induced condition, or a prescription for disulfiram or acamprosate; controls had reported alcohol consumption at least once and had no AUD code or prescription for these drugs (Methods, Supplementary Table 1). Non-EUR-like ancestry groups made up 39% of the sample and 47% of the cases. Case fractions ranged from 2.1% to 10.7% across the groups, yielding effective sample sizes (N_eff) equal to 22–38% of the headcount in the three largest ancestry groups (Table 1). As a sensitivity analysis, we developed a refined case–control definition (AUD-R) restricted to participants with sufficient EHR depth (Methods), which retained 92% of cases and 66% of controls (Supplementary Table 2).

**Fig. 1.**
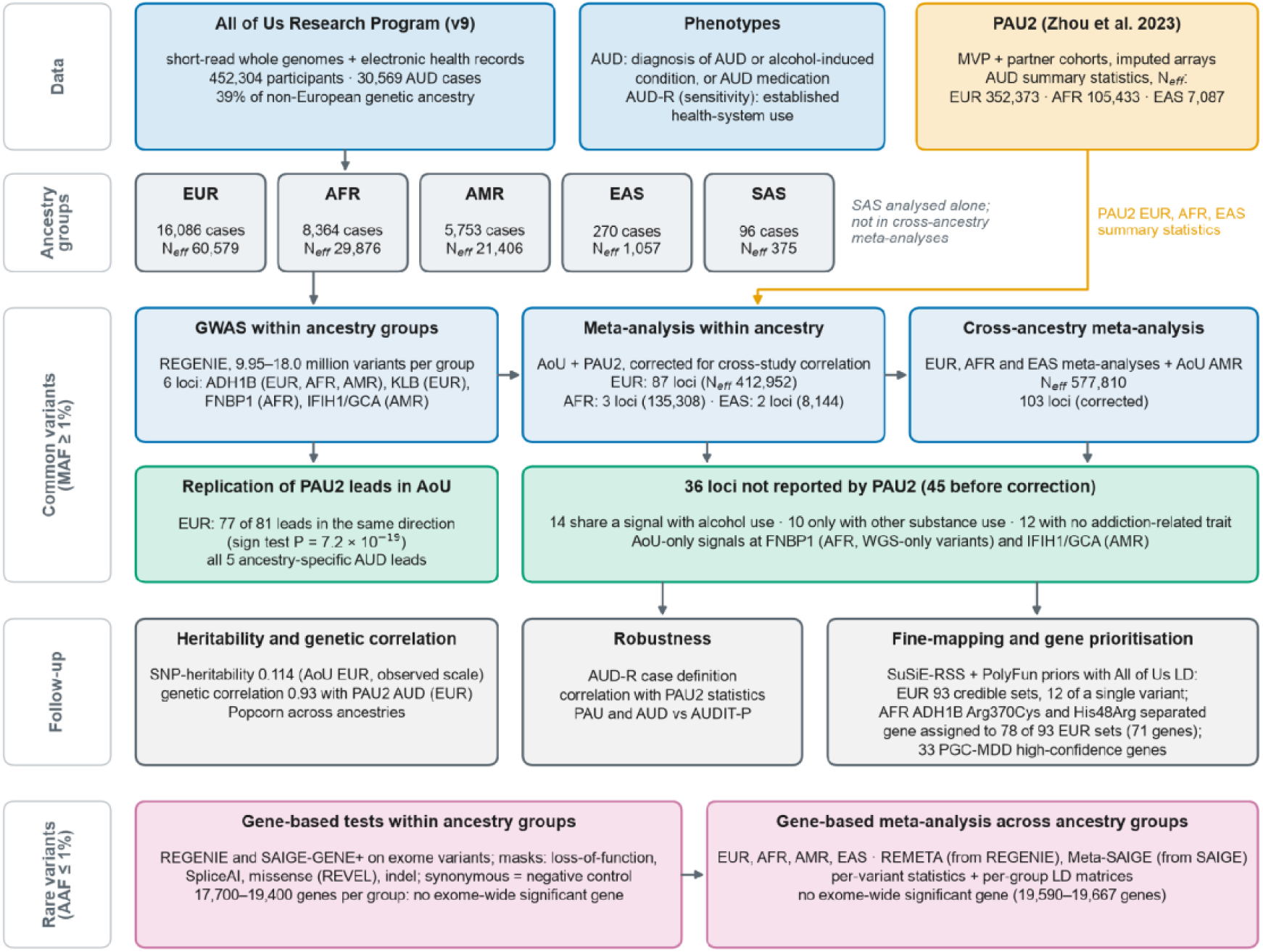
Study overview. All of Us participants with short-read whole-genome sequencing and electronic health records were analysed in five genetically inferred ancestry groups (cases and effective sample size, N_eff, per group; Table 1). Common variants (MAF ≥ 1%) were tested within groups and meta-analysed with the PAU2 AUD summary statistics within ancestry (EUR, AFR, EAS) and across ancestries, together with AoU AMR; SAS was analysed alone. Follow-up analyses: replication of PAU2 lead variants in AoU, comparison of loci not reported by PAU2 with published associations, SNP-heritability and genetic correlation, robustness to the case definition, cross-study correlation and phenotype, and fine-mapping and gene prioritisation. Rare coding variants (alternative-allele frequency ≤ 1%) were tested gene by gene within groups (REGENIE, SAIGE-GENE+) and meta-analysed across groups (REMETA, Meta-SAIGE). AUD-R, AUD restricted to participants with established health-system use.

**Table 1.**
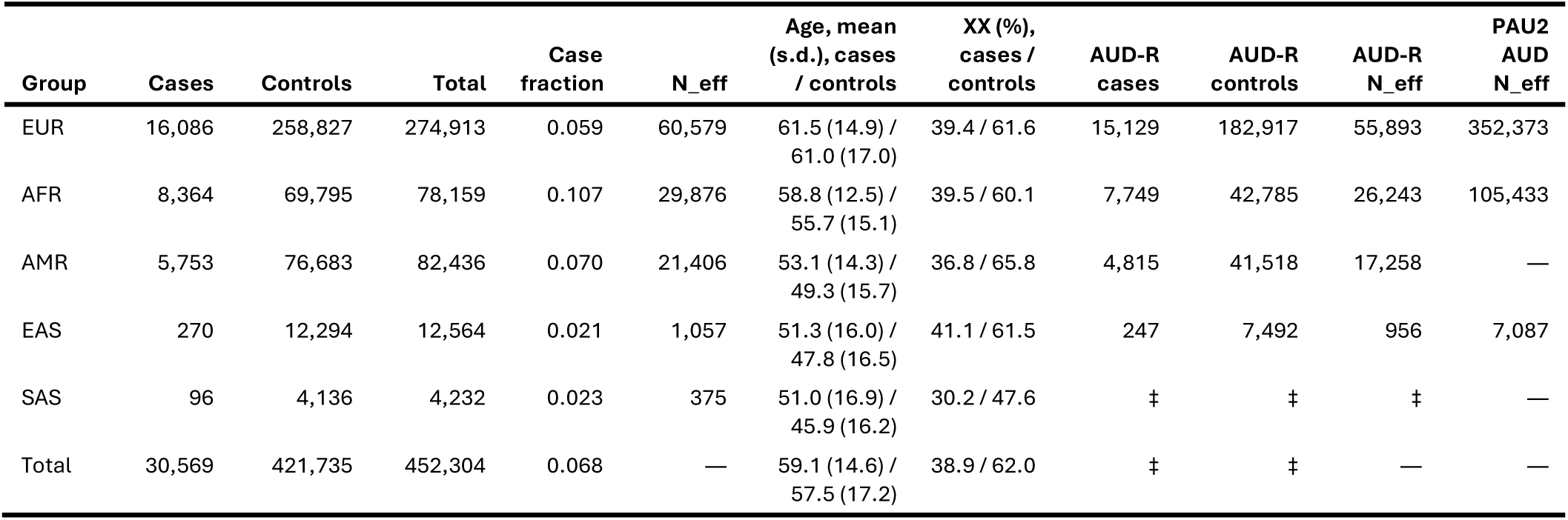
All of Us participants analysed, by genetically inferred ancestry group. EUR, European-like; AFR, African-like; AMR, admixed American-like; EAS, East Asian-like; SAS, South Asian-like. N_eff = 4/(1/Ncases + 1/Ncontrols). Age, at the sampling date; XX, sex-chromosome karyotype from the genome sequence (DRAGEN ploidy); cases / controls of AUD (Total: computed from the group summaries). The PAU2 column gives the maximum per-variant N_eff of the PAU2 AUD summary statistics of the same ancestry used in the meta-analysis. ‡, not shown, in accordance with the AoU Data and Statistics Dissemination Policy.

### Genome-wide association in All of Us

Variants with minor allele frequency (MAF) ≥ 1% were tested within each group (Methods; Supplementary Note 1, Supplementary Fig. 2 and Supplementary Table 3). Six associations at four loci reached GWS (P < 5 × 10^−8^, Fig. 2a–c, Supplementary Table 4). *ADH1B* was the strongest signal in all three large groups: rs1229984 (*ADH1B*2*; C>T, Arg48His) in EUR (T allele: odds ratio [OR] 0.58, P = 3.3 × 10^−56^) and AMR (OR 0.57, P = 2.8 × 10^−26^), with a second, conditionally independent variant (rs34268417, OR 0.90, P = 6.41 × 10⁻⁹) in EUR, and rs2066702 (*ADH1B*3*, Arg370Cys) in AFR (A allele OR 0.77, P = 1.1 × 10^−30^). *KLB* (rs28712821, G allele OR 0.93, P = 4.7 × 10^−10^) was also GWS in EUR.

**Fig. 2.**
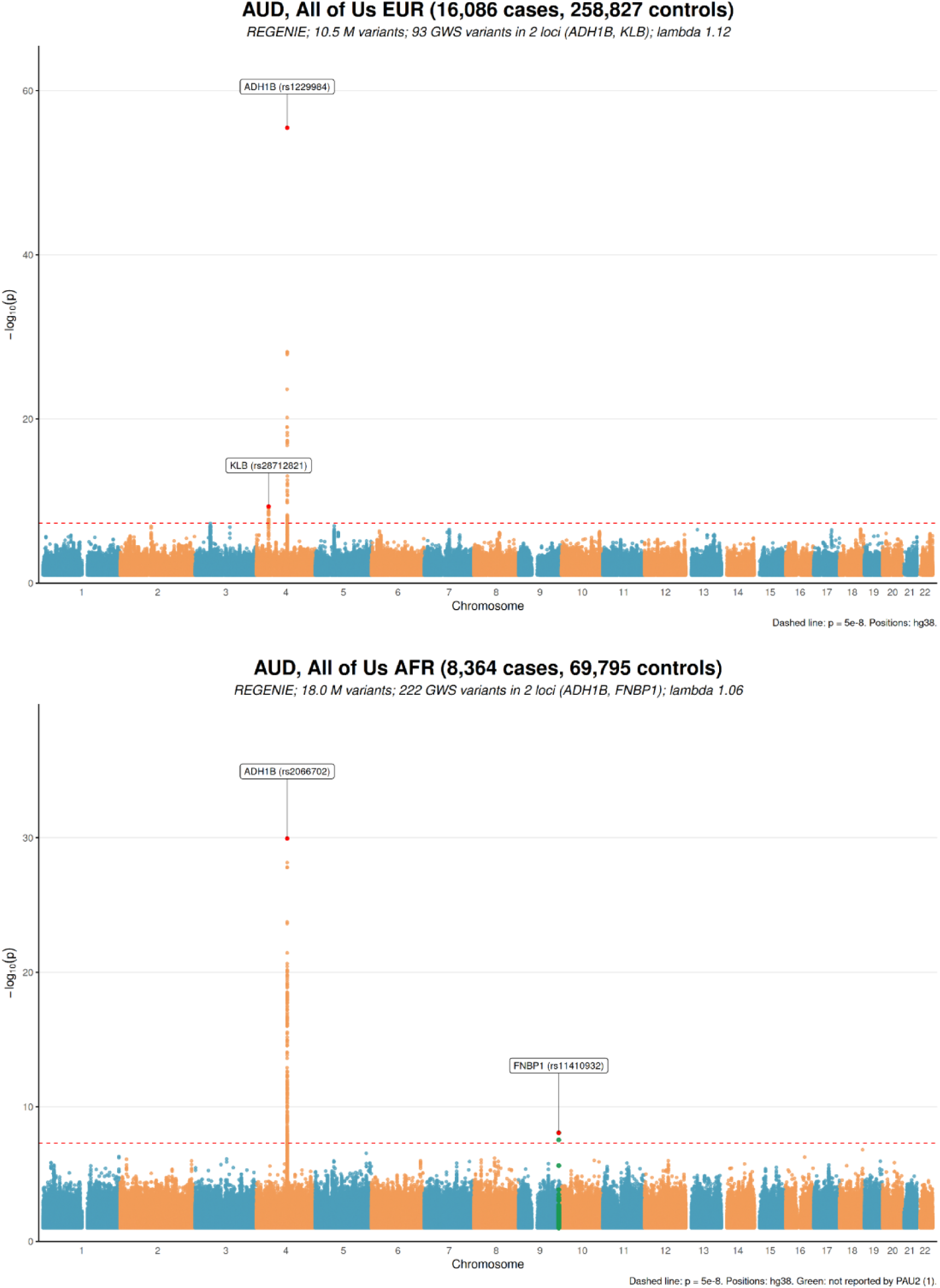
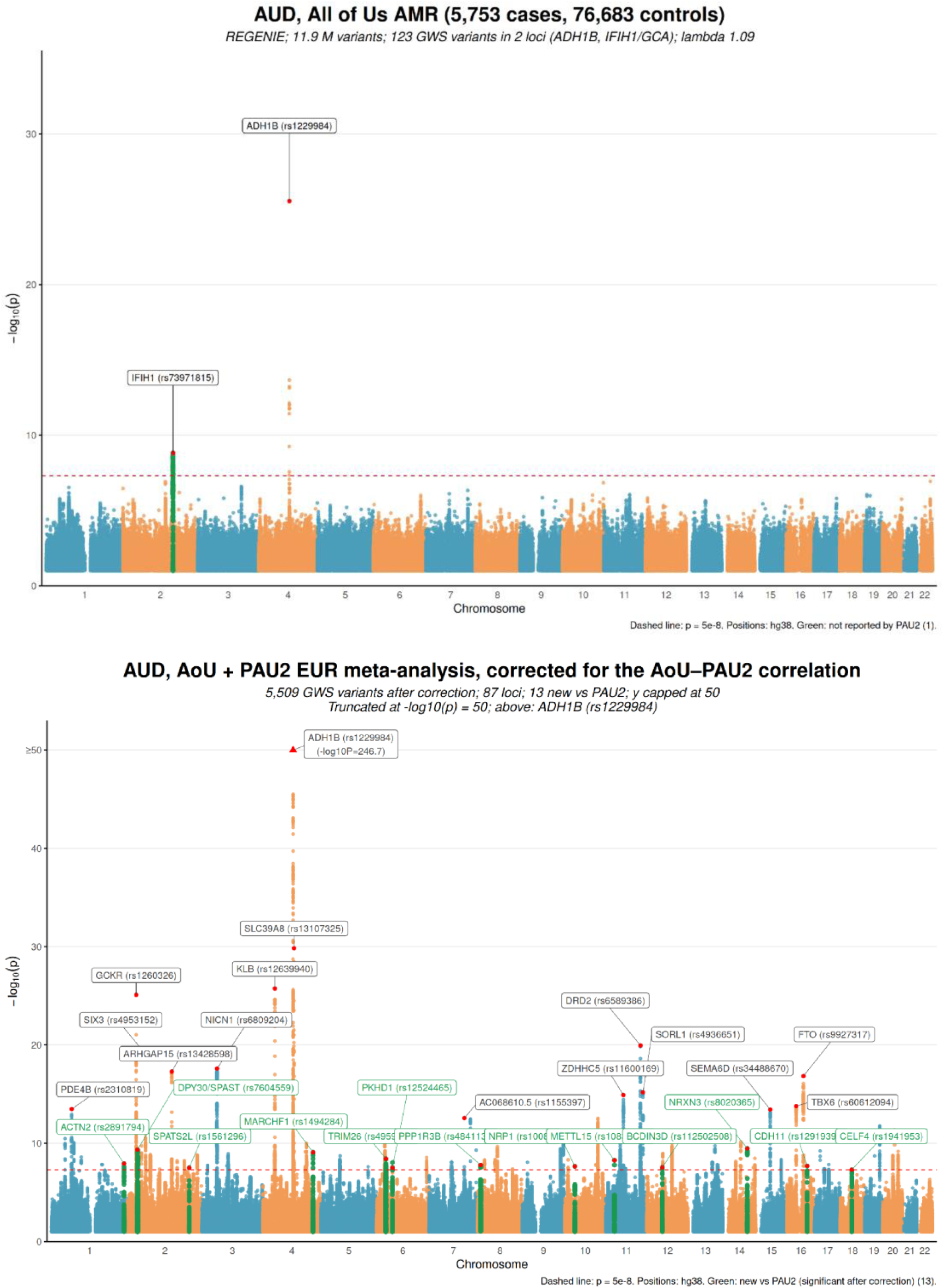
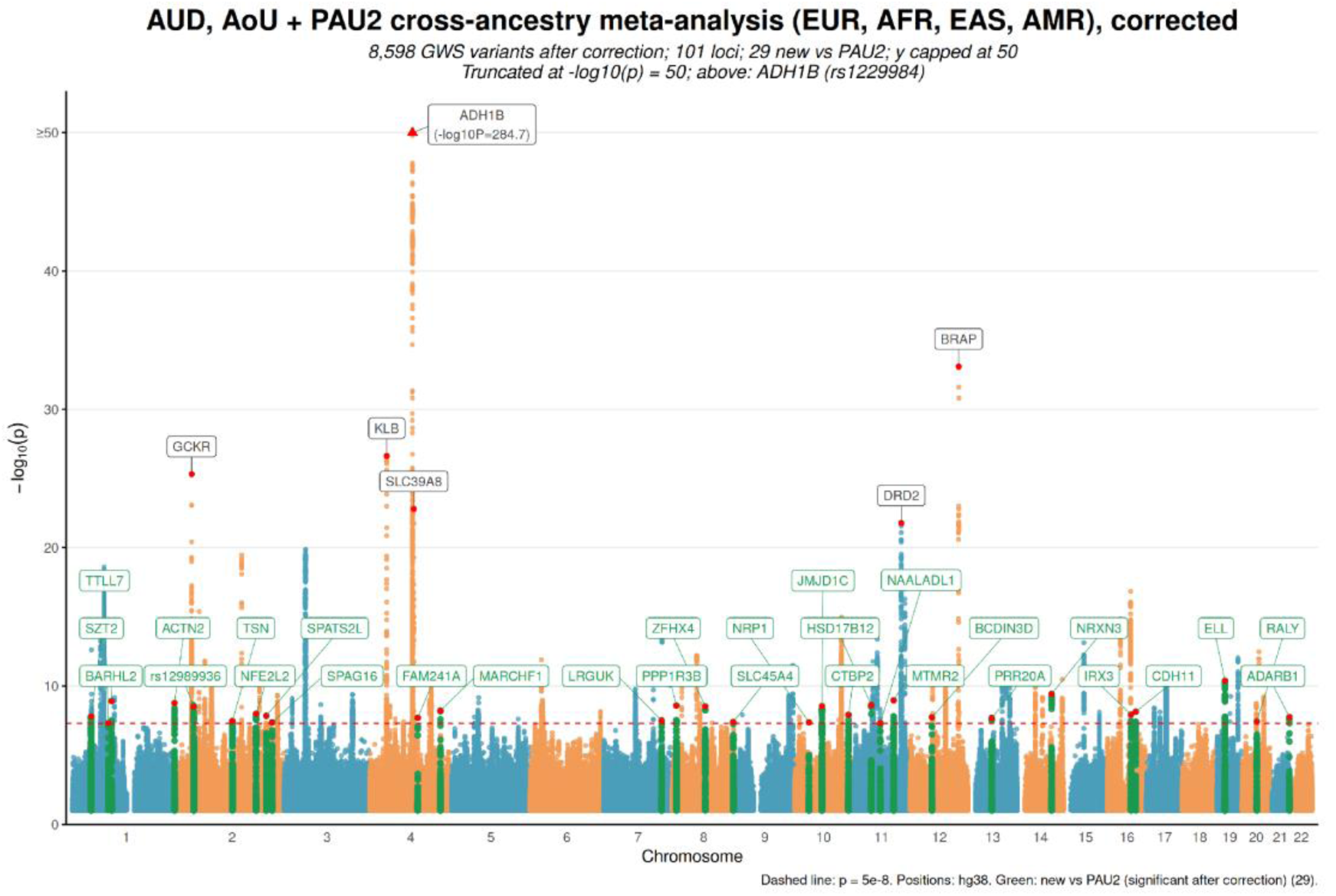
Genome-wide association results. Manhattan plots of AoU EUR (**a**), AFR (**b**) and AMR (**c**), and of the AoU + PAU2 EUR (**d**) and cross-ancestry (**e**) meta-analyses, the latter two corrected for the correlation between AoU and PAU2 statistics. Grey horizontal line, P = 5 × 10^−8^. Green, loci not reported by PAU2 that are significant after correction; labels, nearest gene of each locus lead (in **e**, all such loci, in green, and the six strongest known loci).

Two loci not reported by PAU2 were significant only in non-EUR-like ancestry groups. In AFR, *FNBP1* was associated through rs144102435 (G allele: OR 0.81, P = 2.9 × 10^−8^) and rs11410932, a single-base deletion at chr9:129935121:AT:A (AT allele OR 0.84, P = 8.5 × 10^−9^). The PAU2 AFR analysis did not include these variants or variants in strong LD with them. A region near *IFIH1* and *GCA* was significant in AMR (rs73971815, T allele OR 0.86, P = 1.5 × 10^−9^).

The AoU-only cross-ancestry meta-analysis (EUR, AFR, AMR, and EAS) identified seven loci (Supplementary Fig. 3). These included five reported by PAU2: *ADH1B* (rs1229984, P = 2.2 × 10^−89^), *KLB*, *BSN*, *GCKR* and a locus at 1p31. The other two were *FNBP1* (rs144102435, P = 2.9 × 10^−8^) driven by AFR, and *TTLL7* (rs11163687, P = 2.0 × 10^−8^), not reported by PAU2. A secondary pooled trans-ancestry mega-analysis included all AoU participants in a single analysis, adjusting for global PCs, and identified ten loci. Eight overlapped with the main analyses, whereas *CSTF3* and *NARF* were significant only in the pooled analysis and are not included in the locus counts below (Supplementary Note 2).

### Replication of published loci in All of Us

Of the 85 independent PAU lead variants that PAU2 reported in EUR samples, 81 were present in AoU EUR; 77 (95%) had the same direction of effect (sign test P = 7.2 × 10^−19^), 43 had P < 0.05 in the same direction and 12 passed Bonferroni correction (Fig. 3a, Supplementary Table 5). All five PAU2 ancestry-specific AUD lead variants replicated in direction and at P < 0.05 in the matching AoU group, including *ADH1B* rs2066702 in AFR (P = 1.1 × 10^−30^) and the *ALDH2*-haplotype variant rs3782886 in EAS (P = 5.0 × 10^−6^). Of 98 cross-ancestry PAU lead variants tested in the AoU-only cross-ancestry meta-analysis, 92 (94%) had the same direction (P = 3.5 × 10^−21^; Supplementary Table 5).

**Fig. 3.**
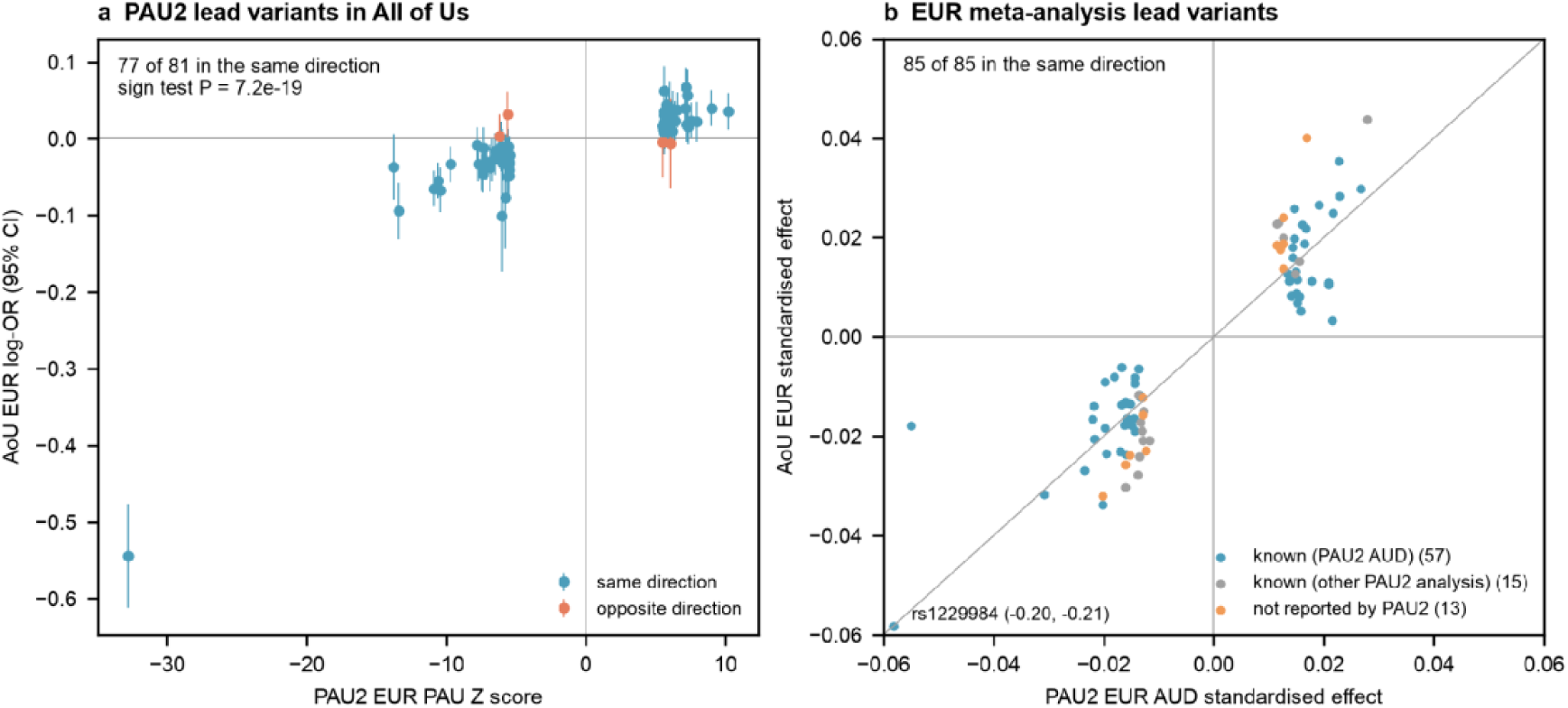
Agreement between All of Us and PAU2. **a**, Effect (log-OR, 95% CI) in AoU EUR at the 81 PAU2 EUR PAU lead variants present in AoU, against the PAU2 Z score, oriented to the PAU2 effect allele; orange, opposite direction. **b**, Standardised effects in AoU EUR and PAU2 EUR AUD at the 85 EUR meta-analysis lead variants present in both studies (loci significant after correction), oriented to the meta-analysis effect allele; colour, status relative to PAU2. *ADH1B* rs1229984 lies outside the axis range and is drawn at the corner with its values.

### SNP-heritability and genetic correlation

Using LD score regression (LDSC) with ancestry-specific AoU LD scores (Methods), observed-scale h^2^_SNP_ (50:50 case–control scale) was higher in AoU EUR than in PAU2 EUR (0.114, s.e. 0.009 versus 0.080, s.e. 0.004; Fig. 4a, Supplementary Table 3). On the liability scale, assuming a lifetime DSM-5 AUD prevalence of 0.326 among EUR US adults, the estimates were 0.17 and 0.12, respectively. In AMR, h^2^_SNP_ was 0.18 (s.e. 0.03) using covariate-adjusted LD scores, whereas in AFR it was not distinguishable from zero (0.055, s.e. 0.028).

**Fig. 4.**
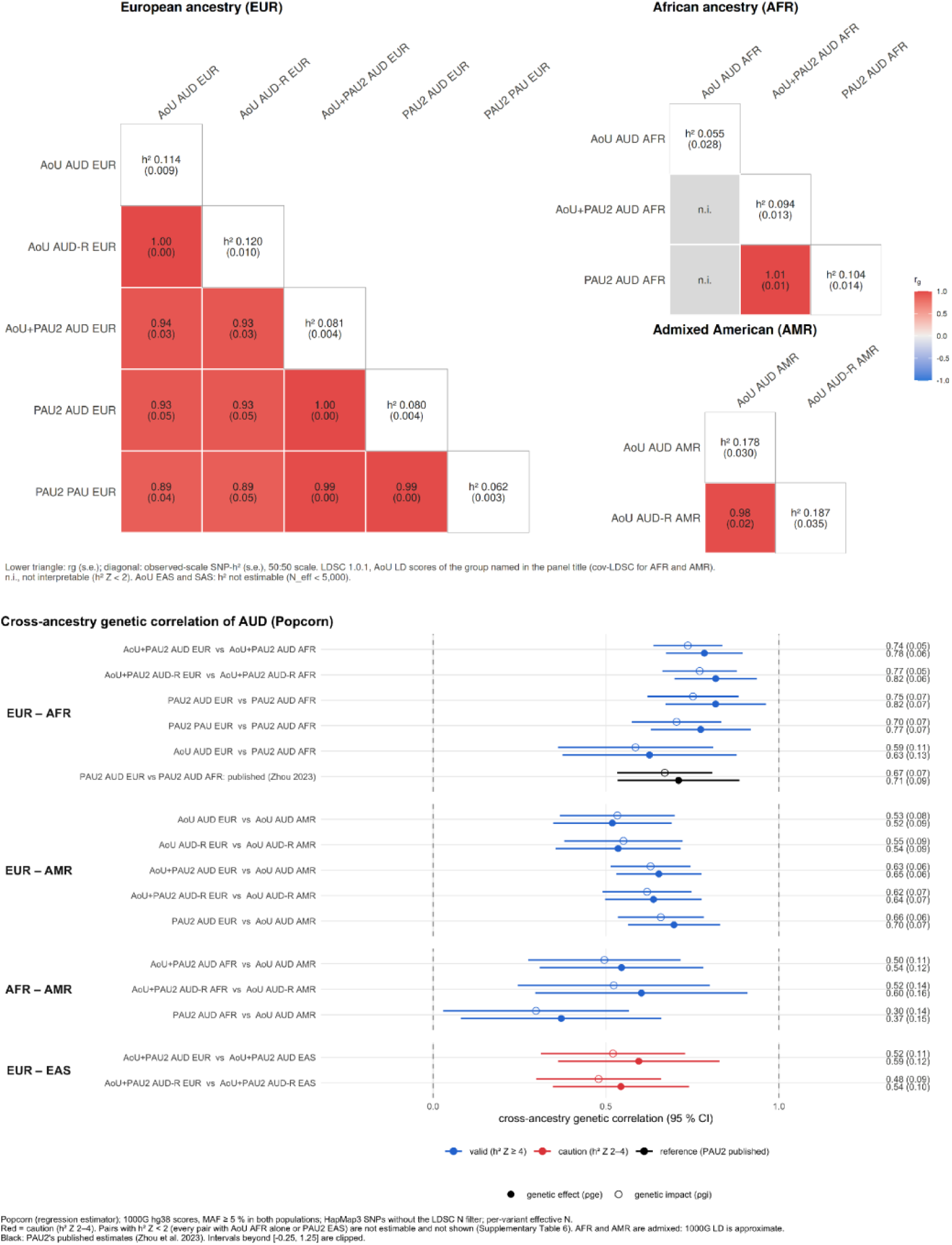
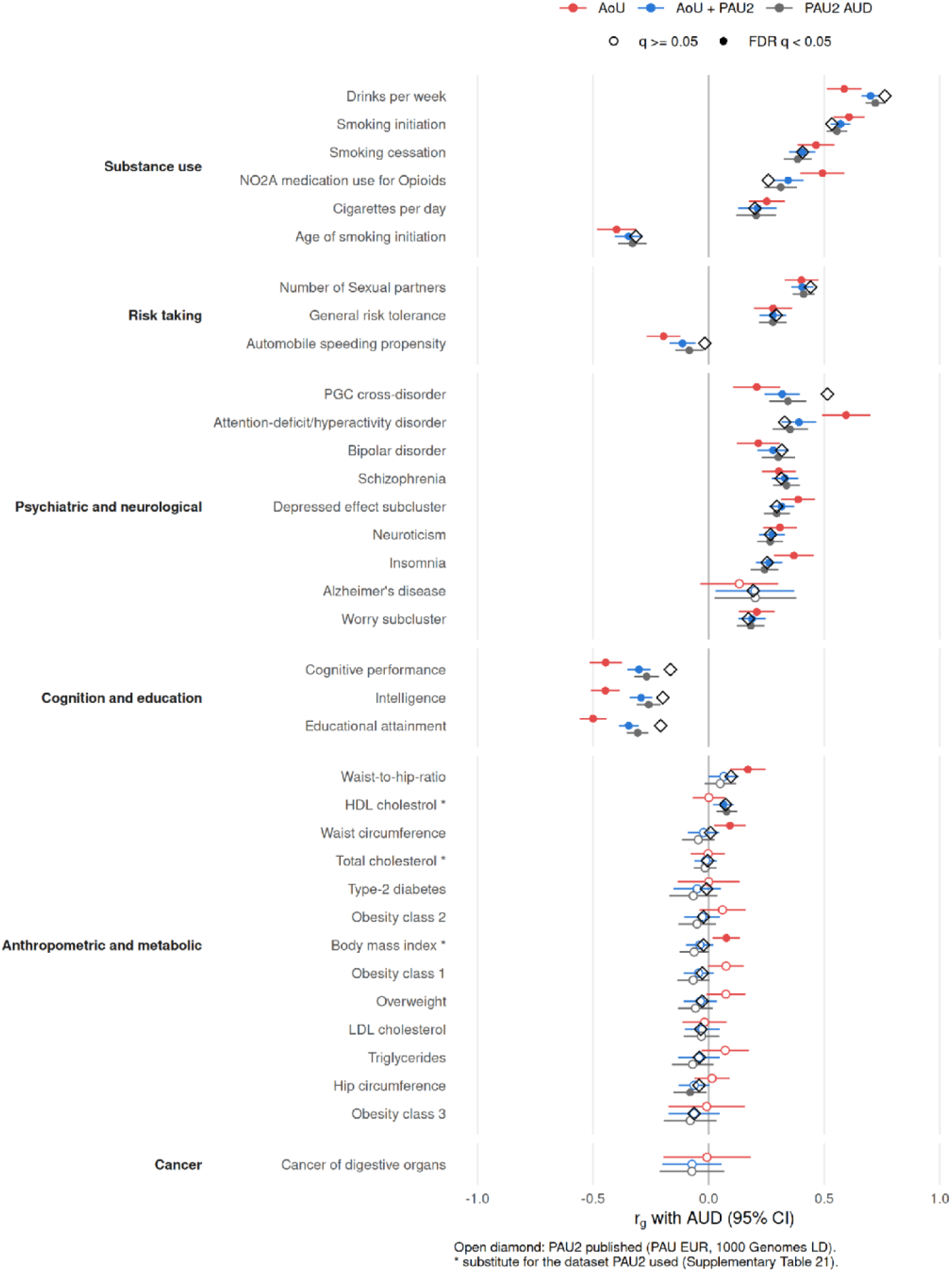
SNP-heritability and genetic correlation. **a**, Observed-scale h^2^_SNP_ (50:50 scale; diagonal) and genetic correlations (lower triangle) of the main AUD datasets within EUR, AFR and AMR, with LD scores computed from AoU genomes of each group (covariate-adjusted for AFR and AMR); n.i., not interpretable (h^2^ Z < 2); EAS and SAS in AoU not estimable. **b**, Genetic-effect correlations across ancestries (Popcorn). **c**, Genetic correlations (95% CI) of AoU AUD, the AoU + PAU2 meta-analysis and PAU2 AUD with PAU2’s comparison traits and with cancer of the digestive organs in EUR, by domain; open diamond, PAU2’s published value (PAU); filled points, FDR q < 0.05; asterisk, substitute for the dataset PAU2 used.

The r_g_ between AoU EUR AUD and PAU2 EUR AUD was 0.93 (s.e. 0.05), and 0.89 (s.e. 0.04) with PAU2 PAU; AUD and AUD-R were genetically indistinguishable (r_g_ = 0.998; Fig. 4a, Supplementary Table 6). Across ancestries (Popcorn; Fig. 4b, Supplementary Table 7), the genetic-effect correlation between the EUR and AFR meta-analyses was 0.78 (s.e. 0.06), whereas the correlations of AoU AMR with EUR were lower (0.52 with AoU EUR; 0.65 with the EUR meta-analysis).

The LDSC cross-trait intercept between AoU and PAU2 was small (0.055 in EUR, 0.038 in AFR; Supplementary Note 3) but indicates correlated null statistics, from shared participants or shared confounding. We corrected every AoU + PAU2 meta-analysis for this intercept and reported corrected results, with uncorrected results presented as a sensitivity analysis (Methods).

We first examined traits for which PAU2 reported r_g_ with PAU, using the same or closest publicly available GWAS summary statistics. Across these 34 traits, the r_g_ estimates for AoU AUD closely tracked those reported by PAU2 (r = 0.88; Fig. 4c, Supplementary Table 8). Compared with PAU2 AUD analysed in the same way, AoU AUD correlated more strongly with ADHD, opioid medication use, lower cognitive performance, low educational attainment and socioeconomic and occupational traits (FDR < 0.05). It correlated less strongly with alcohol consumption (drinks per week; r_g_ = 0.59 versus 0.72; Supplementary Note 4, Supplementary Table 9, Supplementary Fig. 4). These differences may reflect who receives a clinical diagnosis, and genetic correlations with socioeconomic traits can arise through social rather than biological pathways (Discussion).

### Meta-analysis of AoU and PAU2 within ancestry groups

Each AoU ancestry group was meta-analysed with the summary statistics of the matching PAU2 AUD ancestry group (EUR, AFR, EAS), weighting by per-variant N_eff; AoU contributed 14.7%, 22.1% and 13.0% of the N_eff in these respective meta-analyses. The EUR meta-analysis (N_eff 412,952) identified 87 independent loci after sample overlap correction (89 conditionally independent variants; Fig. 2d, Table 2, Supplementary Table 4), led by rs1229984 (P = 1.8 × 10^−247^). AoU and PAU2 agreed in effect direction at all 85 lead variants present in both studies (sign test P = 2.6 × 10^−26^; Fig. 3b).

**Table 2.** Loci not reported by PAU2. One row per region across the EUR, AFR, EAS and cross-ancestry meta-analyses and the AoU-only analyses. Full statistics, literature status and LD-linked traits in Supplementary Tables 4, 12 and 13. P, smallest P across the analyses listed, before correction (Cross, AoU + PAU2 cross-ancestry without SAS; EUR, AFR, AoU + PAU2 per ancestry; †, lead variant not selected by COJO but ≥ 1 Mb from any selected variant; AoU AMR, AoU AFR, AoU cross: All of Us alone). Prior evidence: Alcohol use, the lead shares a signal (LD r^2^ ≥ 0.2 in the matching 1KG population) with a published alcohol-use association (GWAS Catalog, Icick et al. 2025 or LDtrait); Other substance use, externalising, LD-linked (r^2^ > 0.2) associations with these traits only (LDtrait); None, no LD-linked association with alcohol use, other substance use, externalising or risk-taking. P after correction, smallest P after correction for the correlation between AoU and PAU2 statistics over the AoU + PAU2 analyses that found the locus (AoU-only analyses are not affected; Methods, Supplementary Note 3). The 36 loci with P after correction < 5 × 10^−8^ are the final set of loci reported and discussed; §, not genome-wide significant after correction (nine loci). Generated from Supplementary Table 12.

| Locus | Lead variant | Chr:position (GRCh38) | P | P correction | Analyses | Prior evidence |
|---|---|---|---|---|---|---|
| SZT2 | rs2842179 | 1:43,433,956 | 8.7 × 10<sup>−9</sup> | 1.6 × 10<sup>−8</sup> | Cross | *OSU/E* |
| TTLL7 | rs11163687 | 1:83,199,436 | 2.0 × 10<sup>−8</sup> | 2.0 × 10<sup>−8</sup> | AoU cross, Cross | None |
| BARHL2 | rs1526480 | 1:90,744,429 | 6.3 × 10<sup>−10</sup> | 1.2 × 10<sup>−9</sup> | Cross, EUR† | Alcohol use |
| ACTN2 | rs2891794 | 1:236,740,556 | 8.8 × 10<sup>−10</sup> | 1.7 × 10<sup>−9</sup> | Cross, EUR | *OSU/E* |
| DPY30 | rs7604559 | 2:32,048,133 | 2.0 × 10<sup>−10</sup> | 4.4 × 10<sup>−10</sup> | Cross, EUR | Alcohol use |
| XPO1 | rs146542417 | 2:61,503,652 | 3.6 × 10<sup>−8</sup> | 6.5 × 10<sup>−8</sup>§ | EUR† | *OSU/E* |
| TSN | rs1712861 | 2:122,028,662 | 2.0 × 10<sup>−8</sup> | 3.4 × 10<sup>−8</sup> | Cross | None |
| IFIH1 | rs73971815 | 2:162,299,348 | 1.5 × 10<sup>−9</sup> | 1.5 × 10<sup>−9</sup> | AoU AMR | None |
| NFE2L2 | rs1973045 | 2:177,288,732 | 5.5 × 10<sup>−9</sup> | 9.9 × 10<sup>−9</sup> | Cross | Alcohol use |
| SLC39A10 | rs16841170 | 2:195,451,130 | 3.9 × 10<sup>−8</sup> | 7.1 × 10<sup>−8</sup>§ | EUR† | None |
| *SPATS2L* | rs1561296 | 2:200,443,394 | 7.9 × 10<sup>−9</sup> | 1.4 × 10<sup>−8</sup> | Cross, EUR | Alcohol use |
| *SPAG16* | rs11411451 | 2:214,144,320 | 2.8 × 10<sup>−8</sup> | 4.3 × 10<sup>−8</sup> | Cross | None |
| *SPHKAP* | rs67040074 | 2:228,152,698 | 3.5 × 10<sup>−8</sup> | 6.3 × 10<sup>−8</sup>§ | EUR† | Alcohol use |
| *ZBTB20* | rs2722019 | 3:114,425,886 | 4.5 × 10<sup>−8</sup> | 7.6 × 10<sup>−8</sup>§ | Cross | Alcohol use |
| *FAM241A* | rs79532211 | 4:111,475,377 | 1.1 × 10<sup>−8</sup> | 2.0 × 10<sup>−8</sup> | Cross | Alcohol use |
| *MARCHF1* | rs1494284 | 4:163,876,234 | 3.9 × 10<sup>−10</sup> | 8.3 × 10<sup>−10</sup> | Cross, EUR | *OSU/E* |
| *ADCY2* | rs17812877 | 5:7,382,120 | 5.0 × 10<sup>−8</sup> | 8.8 × 10<sup>−8</sup>§ | EUR | None |
| *TMEM170B* | rs58773927 | 6:11,593,260 | 4.3 × 10<sup>−8</sup> | 7.2 × 10<sup>−8</sup>§ | Cross | Alcohol use |
| *TRIM26* | rs4959045 | 6:30,187,268 | 1.8 × 10<sup>−9</sup> | 3.7 × 10<sup>−9</sup> | EUR | None |
| *PKHD1* | rs12524465 | 6:51,528,002 | 1.6 × 10<sup>−8</sup> | 3.0 × 10<sup>−8</sup> | EUR | Alcohol use |
| *LRGUK* | rs691130 | 7:134,141,695 | 1.8 × 10<sup>−8</sup> | 3.1 × 10<sup>−8</sup> | Cross | *OSU/E* |
| *PPP1R3B* | rs4841132 | 8:9,326,086 | 1.4 × 10<sup>−9</sup> | 2.6 × 10<sup>−9</sup> | Cross, EUR | Alcohol use |
| *ZFHX4* | rs2383971 | 8:76,390,117 | 1.6 × 10<sup>−9</sup> | 3.1 × 10<sup>−9</sup> | Cross | *OSU/E* |
| *SLC45A4* | rs10625280 | 8:141,213,072 | 2.3 × 10<sup>−8</sup> | 4.0 × 10<sup>−8</sup> | Cross | None |
| *FNBP1* | rs144102435 | 9:129,925,791 | 2.9 × 10<sup>−8</sup> | 2.9 × 10<sup>−8</sup> | AFR, AoU AFR | None |
| *NRP1* | rs10080 | 10:33,178,180 | 1.2 × 10<sup>−8</sup> | 2.3 × 10<sup>−8</sup> | Cross, EUR | None |
| *JMJD1C* | rs10740118 | 10:63,341,447 | 1.5 × 10<sup>−9</sup> | 2.9 × 10<sup>−9</sup> | Cross | *OSU/E* |
| *CTBP2* | rs4411245 | 10:125,024,212 | 6.8 × 10<sup>−9</sup> | 1.2 × 10<sup>−8</sup> | Cross | None |
| *STK33* | rs79621217 | 11:8,362,711 | 4.7 × 10<sup>−8</sup> | 7.9 × 10<sup>−8</sup>§ | Cross | Alcohol use |
| *METTL15* | rs10835372 | 11:28,622,366 | 2.7 × 10<sup>−9</sup> | 5.4 × 10<sup>−9</sup> | EUR | Alcohol use |
| *HSD17B12* | rs7110115 | 11:43,758,643 | 1.2 × 10<sup>−9</sup> | 2.4 × 10<sup>−9</sup> | Cross, EUR† | Alcohol use |
| *NAALADL1* | rs533018 | 11:65,051,746 | 2.8 × 10<sup>−8</sup> | 4.8 × 10<sup>−8</sup> | Cross, EUR | None |
| *MTMR2* | rs1271744 | 11:95,861,137 | 5.5 × 10<sup>−10</sup> | 1.1 × 10<sup>−9</sup> | Cross | Alcohol use |
| *BCDIN3D* | rs7138803 | 12:49,853,685 | 1.0 × 10<sup>−8</sup> | 1.8 × 10<sup>−8</sup> | Cross, EUR | Alcohol use |
| *SPPL3* | rs4454799 | 12:120,879,272 | 4.7 × 10<sup>−8</sup> | 8.3 × 10<sup>−8</sup>§ | EUR | Alcohol use |
| Locus | Lead variant | Chr:position (GRCh38) | P | P correction | Analyses | Prior evidence |
| *PRR20A* | rs7992016 | 13:55,121,126 | 1.2 × 10<sup>−8</sup> | 2.1 × 10<sup>−8</sup> | Cross | *OSU/E* |
| *NRXN3* | rs8020365 | 14:79,470,873 | 1.5 × 10<sup>−10</sup> | 3.4 × 10<sup>−10</sup> | Cross, EUR | Alcohol use |
| *IRX3* | rs10596854 | 16:54,598,382 | 6.4 × 10<sup>−9</sup> | 1.1 × 10<sup>−8</sup> | Cross | Alcohol use |
| *CDH11* | rs12919399 | 16:65,733,950 | 4.0 × 10<sup>−9</sup> | 7.2 × 10<sup>−9</sup> | Cross, EUR | None |
| *CELF4* | rs1941953 | 18:37,574,927 | 2.7 × 10<sup>−8</sup> | 5.0 × 10<sup>−8</sup> | Cross, EUR | *OSU/E* |
| *TMEM38A* | rs2547123 | 19:16,691,746 | 3.1 × 10<sup>−8</sup> | 5.0 × 10<sup>−8</sup> | AFR | None |
| *ELL* | rs7256534 | 19:18,475,981 | 1.9 × 10<sup>−11</sup> | 4.2 × 10<sup>−11</sup> | Cross | Alcohol use |
| *RALY* | rs10626111 | 20:33,949,377 | 2.2 × 10<sup>−8</sup> | 3.7 × 10<sup>−8</sup> | Cross | *OSU/E* |
| *ADARB1* | rs7282639 | 21:45,071,240 | 1.0 × 10<sup>−8</sup> | 1.8 × 10<sup>−8</sup> | Cross | *OSU/E* |
| *TCF20* | rs9623534 | 22:42,169,194 | 3.5 × 10<sup>−8</sup> | 6.0 × 10<sup>−8</sup>§ | Cross | Alcohol use |

*Abbreviations: OSU/E, other substance use or externalising.*

Of the 87 loci, 59 contained a GWS variant in PAU2 EUR AUD, 15 were significant in PAU2 only for PAU or in its cross-ancestry PAU analysis, and 13 had no GWS variant in any PAU2 release within 500 kb (Table 2). To compare our loci with PAU2 on equal terms, we applied the same locus definition to the PAU2 EUR AUD summary statistics alone, using PAU2’s procedure and parameters (clumping, then conditional analysis of the lead variants; Methods) and the 1000 Genomes (1KG) European reference. This gave 60 loci, of which 54 overlapped one or more of our 87 loci; five were no longer GWS and one (SSH2) remained GWS but was not selected in the conditional analysis. All 13 novel loci were supported by both studies: AoU P values ranged from 6 × 10^−6^ to 0.04 in the same direction as PAU2, and PAU2 P values ranged from 7 × 10^−8^ to 4 × 10^−6^. The strongest novel associations were *NRXN3* (rs8020365, P = 3.4 × 10^−10^), *DPY30*/*SPAST* (rs7604559, P = 4.4 × 10^−10^), *MARCHF1* (rs1494284, P = 8.3 × 10^−10^) and near *TRIM26* (rs4959045, P = 3.7 × 10^−9^).

The AFR meta-analysis (N_eff 135,308) identified *ADH1B* (rs2066702, P = 1.5 × 10^−81^), *TMEM38A* (rs2547123, P = 4.99 × 10^−8^) and *FNBP1* (driven by AoU only). The EAS meta-analysis (N_eff 8,144) identified *ALDH2*/*BRAP*, led by rs3782886 (P = 8.2 × 10^−34^), with rs671 (*ALDH2*2*) at P = 2.5 × 10^−32^, and *ADH1B* (rs1229984, P = 9.3 × 10^−20^).

### Cross-ancestry meta-analysis

The cross-ancestry meta-analysis combined the EUR, AFR and EAS meta-analyses with AoU AMR, for which no PAU2 data exist (N_eff 577,810); SAS (96 cases) was analysed separately (Methods). This identified 101 loci by conditional analysis using the EUR LD reference (Fig. 2e, Supplementary Table 4). Of the 101 loci, 55 contained a GWS variant in a PAU2 AUD release, 17 were significant only for PAU in PAU2, and 29 had no significant PAU2 variant within 500 kb. Nineteen of the 29 new loci were not genome-wide significant in any per-ancestry meta-analysis: most were sub-threshold in EUR (P = 10^−7^–10^−6^) and reached GWS with concordant AFR, EAS or AMR effects, the strongest being *ELL* (rs7256534, P = 4.2 × 10^−11^; same direction in all four groups). Adding AoU AMR to the three PAU2-matched groups gained 12 loci, eight of them new, and lost five (Supplementary Table 10). In addition, we listed separately two ancestry-specific signals that the EUR reference could not resolve (*ALDH2*/*BRAP*, carried by the EAS meta-analysis, and *FNBP1*, carried by AoU AFR), yielding 103 loci in total.

The PAU2 heterogeneity filter (Cochran’s Q P < 5 × 10^−8^) would have removed rs1229984 from this meta-analysis (I^2^ = 97%). However, the heterogeneity arose from allele frequency differences, not effect size: in the sample-size-weighted scheme Z scales with β√(2p(1−p)N) (β, per-allele log odds ratio), and the T allele frequency of rs1229984 ranges from 0.011 (AFR) to 0.60 (EAS), whereas the standardised effects were similar across groups (β −0.15 to −0.22; Supplementary Note 5). We therefore removed variants only when heterogeneity was significant on both scales (Methods), which retained rs1229984 and 48 other genome-wide significant variants (Supplementary Table 11).

### Loci not reported by PAU2 in the context of prior studies

Merging overlapping regions, the AUD analyses yielded 36 loci not reported by PAU2 (Table 2; nine additional loci were significant only without sample overlap correction, Supplementary Note 3). We compared these 36 loci with the GWAS Catalog, a recent multi-ancestry AUD study^12^ and LDtrait, counting a published association as the same signal if r^2^ ≥ 0.2 with our lead variant (Supplementary Tables 12 and 13). Seven loci share a signal with a GWS AUD association from an earlier study, *PKHD1*^9^, *PPP1R3B*^10^, *HSD17B12*^17^ and *IRX3*^12^, or from a multi-trait AUD analysis, *BARHL2*, *METTL15* and *FAM241A*^18^; the other 29 are new for AUD. Fourteen of the 36 loci, including these seven, share a signal with a published measure of alcohol use, most often drinks per week^19^. The remaining 22 new loci have no LD-linked alcohol association: ten share a signal only with other substance use or externalising behaviour, most often smoking (*MARCHF1*, *ACTN2*, *JMJD1C*, *ZFHX4*, *SZT2*, *ADARB1*, *PRR20A*, *LRGUK*, *RALY*, *CELF4*), and 12 have no LD-linked association with any addiction-related trait (*CDH11*, *CTBP2*, *FNBP1*, *IFIH1*, *NAALADL1*, *NRP1*, *SLC45A4*, *SPAG16*, *TMEM38A*, *TRIM26*, *TSN*, *TTLL7*).

### Ancestry-specific signals detected by whole-genome sequencing

The AFR *FNBP1* association was carried by two variants in moderate LD (r^2^ = 0.62 in 1KG AFR), rs144102435 (MAF 5%, call rate 99.4%) and rs11410932 (MAF 8%, call rate 97.0% in cases and 97.01% in controls). Variants in LD with rs144102435 showed associations proportional to their r^2^; no other variant within 500 kb had P < 10^−5^ (Supplementary Fig. 5), and the association weakened under AUD-R (rs144102435 P = 1.6 × 10^−5^). We therefore considered this locus suggestive. The AMR *IFIH1*/*GCA* association formed an LD block in which P decreased smoothly with r^2^ to the lead variant. The association was absent in AoU AFR, where the risk allele is common (40%; P = 0.62; difference from AMR P = 4.8 × 10^−6^), and in EUR, where it is rare (1%), and was stronger under AUD-R (rs9287818, P = 1.2 × 10^−10^).

In the EUR meta-analysis, 21 genome-wide significant variants were present only in the AoU WGS data (20 in the *ADH gene* cluster, one at *KLB*); none defined a separate locus.

### Robustness

Results for AUD-R closely matched AUD: 84 of the 91 AUD-R loci in EUR and 93 of the 103 cross-ancestry AUD-R loci overlapped an AUD locus, and the remaining AUD-R loci were close to genome-wide significance for AUD (P ≤ 2 × 10^−6^; Supplementary Table 14, Supplementary Fig. 6). Without the correction for the AoU–PAU2 cross-trait intercept, four more loci in EUR (*RABGAP1L*, *NAALADL1*, *SPPL3* and *ADCY2*), six more cross-ancestry loci and the nine additional loci not reported by PAU2 noted above were genome-wide significant (Supplementary Note 3, Supplementary Table 15). Meta-analysing AoU AUD with PAU2 PAU, which adds UKB AUDIT-P to the PAU2 AUD cohorts, identified 99 loci in EUR and 106 cross-ancestry loci (Supplementary Table 16, Supplementary Fig. 7). When we derived the AUDIT-P component of PAU2 PAU by subtracting its AUD component and compared it with the AUD effect at each lead variant (Methods), only *SPPL3* (rs4454799) deviated significantly, with opposite directions for AUD and AUDIT-P (P_diff_ = 2.4 × 10^−5^; Supplementary Fig. 8).

### Rare-variant gene-based tests

Gene-based tests of rare coding variants, both within ancestry groups and meta-analysed across EUR, AFR, AMR and EAS, were well calibrated: genomic inflation (λ) of the synonymous control mask was 0.86–1.11 across frequency bins, tests and methods (Supplementary Fig. 9). No gene reached exome-wide significance for AUD or AUD-R, either across ancestries or within any ancestry group.

### Fine-mapping

Fine-mapping of the per-ancestry meta-analyses with functional priors and in-sample AoU LD identified 93 95% credible sets at 78 of the 82 fine-mapped loci in EUR (Fig. 5a, Supplementary Table 17). The median credible set contained 12 variants, 25 sets contained five variants or fewer and 12 resolved to a single variant. Thirty-two variants had a posterior inclusion probability (PIP) ≥ 0.5 and 12 had a PIP ≥ 0.95. Of the pre-specified positive controls, variants with established functional effects at known loci (Methods), the missense variants *ADH1B* rs1229984 (PIP 1.00), *GCKR* rs1260326 (0.99) and *SLC39A8* rs13107325 (1.00) formed single-variant sets, and the *FTO* regulatory variant rs1421085 led a set of 39 variants (PIP 0.58). Nine loci contained more than one independent signal: seven sets in the *ADH* cluster (three near *ADH1B*, and one each at *ADH4*, *TRMT10A*, *MTTP* and *EIF4E*), three at *DRD2*/*TMPRSS5*, and two each at *KLB*, *SIX3*, *PENK*, *CSMD3*, *SORL1*, 3p21 (*RHOA*/*RNF123*) and 14q32 (*KIF26A*). In AFR, the *ADH1B* locus resolved into two independent single-variant signals, the coding variants rs2066702 (*ADH1B*3*, Arg370Cys; PIP 0.99) and rs1229984 (*ADH1B*2*, Arg48His; PIP 1.00), and the *TMEM38A* locus into a set of 17 variants. In EAS, rs1229984 formed a single-variant set (PIP 1.00), and the *ALDH2*/*BRAP* signal was assigned to rs3782886 (*BRAP*) rather than rs671 (*ALDH2*2*, Glu504Lys); the two variants are in strong LD in EAS and their association statistics are indistinguishable at this sample size (|Z| 12.2 and 11.9), so statistical fine-mapping cannot separate them.

**Fig. 5.**
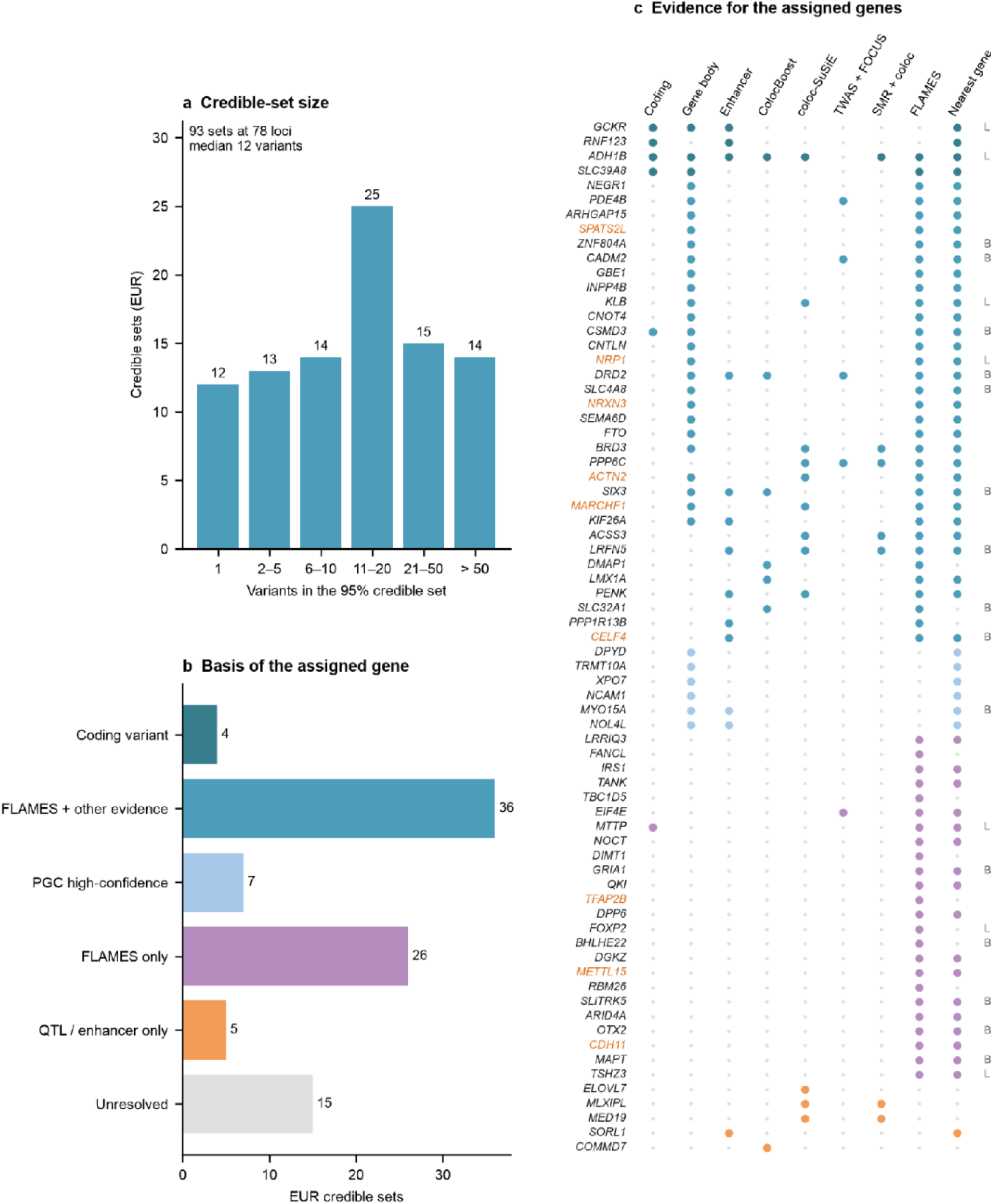
Fine-mapping and gene prioritisation in the EUR meta-analysis. **a**, Size of the 93 95% credible sets of the AoU + PAU2 EUR meta-analysis (78 loci significant after correction). **b**, Basis of the gene assigned to each credible set, by the first rule that applies (Methods). **c**, Lines of evidence for each of the 71 assigned genes (union over its credible sets), coloured by the basis of its assignment as in **b**: coding, protein-altering or splice variant with posterior probability ≥ 0.1; gene body, whole credible set within the gene; enhancer, credible-set posterior probability ≥ 0.5 in ABC or ENCODE-rE2G elements linked to the gene; ColocBoost and coloc-SuSiE, colocalisation with an expression, splicing or protein QTL of the gene; TWAS + FOCUS, TWAS P < 3.69 × 10^−8^ and FOCUS PIP > 0.5 in the locus; SMR + coloc, Bonferroni-significant SMR and colocalisation; FLAMES, the gene named by FLAMES; nearest gene, nearest protein-coding gene of the top variant. Orange gene names, loci not reported by PAU2; B and L, expressed mainly in brain or in liver and gut (GTEx v8).

In an exploratory cross-ancestry analysis, SuSiEx combined the EUR, AFR and EAS meta-analyses with AoU AMR results, using ancestry-specific AoU LD and no functional priors. It identified 113 credible sets across 103 regions (Supplementary Table 18, Supplementary Note 6). Five sets were specific to non-EUR-like ancestry groups. These were *ADH1B* rs2066702 and *TMEM38A* in AFR, *IFIH1*/*GCA* and a set near *PTPRF* on 1p34 in AMR, and *ALDH2*/*BRAP* in EAS. *ADH1B* rs1229984 formed a single-variant set shared by all four ancestry groups. Credible sets shared by two or more groups were more often narrower than the matched set in EUR (11 of 24) than wider (4 of 24).

Fine-mapping each AoU GWAS alone, with its in-sample LD and uniform priors (Methods), allowed variants absent from PAU2 to enter credible sets (Supplementary Table 17). At *FNBP1*, the AFR signal resolved into a set of two intronic variants, the single-base deletion rs11410932 (PIP 0.76) and rs144102435 (PIP 0.24). In AMR, *ADH1B* rs1229984 formed a single-variant set (PIP 1.00), and sets of 112, 38, 94 and 26 variants lay at *IFIH1*/*GCA*, near *PTPRF* on 1p34, at *SLC4A8,* and at *TTLL7*. The first three overlapped SuSiEx sets carried by AMR. *TTLL7* is a locus not reported by PAU2, and its set contained the locus lead variant (rs11163687; PIP 0.04).

### Gene prioritisation

As in the Psychiatric Genomics Consortium study of major depression (PGC-MDD)^20^, a gene was called high-confidence if (1) all variants of a credible set lay within its gene body, (2) it was significant in a transcriptome-wide association study (TWAS), fine-mapped by FOCUS and colocalised, or (3) its plasma protein was significant in a proteome-wide association study (PWAS) and colocalised. Of the 93 credible sets in EUR, 43 lay entirely within a gene body, 33 of them within one of 32 protein-coding genes (criterion 1; Supplementary Table 19). These included the genes of the three missense positive controls (*ADH1B*, *GCKR*, *SLC39A8*) and *KLB*, *DRD2*, *FTO*, *PDE4B*, *NCAM1*, *NEGR1*, *CADM2* and *ZNF804A*, and five genes at loci not reported by PAU2: *SPATS2L*, *MARCHF1*, *NRP1*, *NRXN3* and *ACTN2*. At *NRP1*, the credible set contained six variants, and the lead variant (rs10080) had a PIP of 0.91. *TRMT10A* comes from one of the additional sets in the *ADH* cluster, which may reflect LD mismatch (Discussion). In AFR and EAS, the *ADH1B* sets lay within *ADH1B*.

Colocalisation with expression, splicing or plasma-protein quantitative trait loci (QTL) linked 42 of the 93 credible sets in EUR to 84 genes (Supplementary Table 19). Three genes met criterion 2 (Supplementary Table 20): *DRD2* (already identified under criterion 1) and *PPP6C* at reported credible sets, and *ADCY2* at a locus significant only without sample overlap correction. No gene met criterion 3. Together, the three criteria yielded 33 unique high-confidence genes at the reported credible sets. Summary-data-based Mendelian randomisation (SMR) with colocalisation supported a further 21 genes, enhancer links connected 16 sets to 57 genes, and FLAMES nominated a gene for 66 sets (Supplementary Note 6).

Combining these lines of evidence, 78 of the 93 credible sets in EUR were assigned a gene (71 genes; Fig. 5b,c; Supplementary Table 19). Four were assigned by a coding variant (*ADH1B* Arg48His, *GCKR* Pro446Leu, *SLC39A8* Ala391Thr and *RNF123* Arg387Gln), 36 by FLAMES together with high-confidence colocalisation or enhancer evidence, seven by high-confidence genes alone, 26 by FLAMES alone and five by colocalisation or enhancer evidence alone. Fifteen sets remained unresolved, including five regions where several colocalising or enhancer-linked genes were equally supported (3p21, 11p11.2, 12q13, 16p11.2 and 19q13). The assigned gene was the nearest gene in 63 sets. Of the 12 sets at loci not reported by PAU2, nine were assigned a gene: *ACTN2*, *SPATS2L*, *MARCHF1*, *NRP1*, *NRXN3* and *CELF4* with convergent evidence, and *TFAP2B*, *METTL15* and *CDH11* by FLAMES. Fifteen assigned genes were expressed mainly in the brain and seven mainly in liver or gut (Fig. 5c). In AFR, both single-variant sets were assigned to *ADH1B*, which was also supported by its plasma protein level, and the *TMEM38A* set remained unresolved. In EAS, rs1229984 was assigned to *ADH1B* and the second signal is reported as *ALDH2*/*BRAP*. We also tested the 160 candidate genes of these credible sets for rare-variant association in the matching ancestry group, combining masks, frequency bins and tests per gene; none was significant after Bonferroni correction over genes.

### Tissue, cell-type and pathway enrichment

AUD heritability in the AoU + PAU2 EUR meta-analysis was enriched in genes specifically expressed in the brain (S-LDSC P = 1.5 × 10^−3^; MAGMA P = 1.7 × 10^−4^), and not in liver, blood or any other tissue (Supplementary Fig. 10, Supplementary Table 21). Within the brain, enrichment was confined to neurons, mostly inhibitory types. Among open-chromatin regions of brain cell types, heritability was enriched in those of cortical excitatory neurons (layer 4 intratelencephalic, P = 1.3 × 10^−4^). These enrichments were driven mainly by PAU2, whereas AoU alone had no significant tissue or cell-type enrichment (Supplementary Note 7).

Genome-wide, genes of postsynaptic gene sets were more strongly associated with AUD than other genes (Supplementary Table 22). The strongest set was the postsynaptic density membrane (EUR P = 1.6 × 10^−6^, cross-ancestry P = 4.4 × 10^−8^). It drew on 12 loci and, in EUR, remained at P ≤ 6.1 × 10^−6^ when any single locus was removed. It was also enriched in PAU2 alone (P = 5.2 × 10^−6^). Ethanol oxidation and retinol metabolism were enriched only through the *ADH* gene cluster. Synaptic terms in SynGO were enriched among the prioritised genes and among the high-confidence genes alone (*CADM2*, *DRD2*, *NCAM1* and *NRP1* in the postsynaptic membrane, FDR 5 × 10^−4^). Drug-target enrichment reflected single loci, such as *DRD2* for antipsychotics, and the *ADH* cluster rather than the opioid receptors for naltrexone (Supplementary Note 7, Supplementary Table 23).

### Polygenic prediction in All of Us

Polygenic scores trained on PAU2 alone predicted AUD in unrelated AoU participants (Fig. 6, Supplementary Table 24). In EUR, the SBayesR score explained 3.6% of the variance in liability (95% CI 3.2–3.9%; area under the curve [AUC] 0.62), with an odds ratio of 1.49 per s.d. and of 3.9 (95% CI 3.5–4.3) between the top and bottom deciles. SBayesRC and clumping and thresholding performed similarly. Across ancestry groups, prediction accuracy was lowest in AFR (0.4%, against 3.2% in EUR), where multi-ancestry training doubled it (0.8%), and was 1.5% in AMR with either training. EAS estimates were imprecise (Supplementary Table 24).

**Fig. 6.**
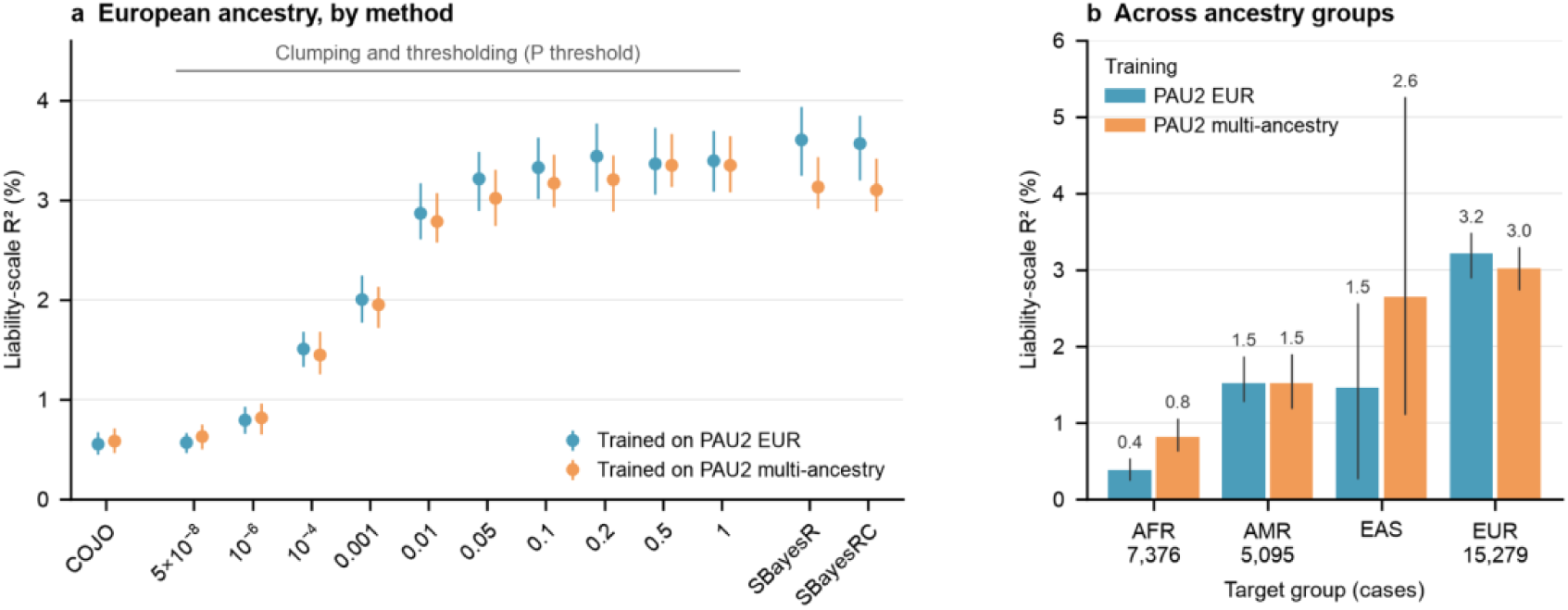
Polygenic prediction of AUD in All of Us. Liability-scale R^2^ (population prevalence 0.103; 95% CI from 100 bootstraps) beyond PCs 1–10 of scores trained on PAU2 AUD EUR (blue) or on the PAU2 multi-ancestry meta-analysis (orange), in unrelated AoU participants. **a**, EUR, by method: COJO-selected variants, clumping and thresholding at ten P thresholds, SBayesR and SBayesRC. **b**, By target group: clumping and thresholding with the cross-ancestry variant set at the best of 11 P thresholds in AFR, AMR and EAS, and with the within-ancestry set at P ≤ 0.05 in EUR; numbers above the bars show R^2^ (%); numbers below each group show its number of cases. Every score, AUD-R and the other measures of accuracy are reported in Supplementary Table 24.

## Discussion

AoU contributed five main advances to the genetics of AUD: an independent test of published loci, expanded discovery of novel associations, identification of associations confined to non-EUR-like ancestry groups, WGS that resolved signals missed by imputation and provided ancestry-matched LD references, and an EHR-defined phenotype with a distinct genetic profile. Combined with PAU2, this analysis yielded 87 loci in EUR and 103 cross-ancestry loci, including 36 not reported by PAU2 and 29 new for AUD. Fine-mapping assigned genes to 78 of 93 credible sets in EUR, including high-confidence genes at five new loci (*ACTN2*, *MARCHF1*, *NRP1*, *NRXN3* and *SPATS2L*).

Published AUD and PAU loci mainly come from MVP and UKB volunteers and have lacked a comparably large independent test^11^. Their effects agreed in direction with AoU at 77 of 81 PAU2 lead variants and at all 85 EUR meta-analysis lead variants present in both studies, so they are unlikely to be artefacts of those cohorts. AoU nonetheless contributed only 15% of the EUR N_eff, and most new loci reached GWS only in the combined analysis, so they require independent replication. Of the 29 new loci, 17 share a signal with alcohol consumption or other substance use^19^, which supports them biologically but leaves open whether they act on consumption, on the transition to disorder or on both. The remaining 12 new loci have no LD-linked association with any addiction-related trait and extend AUD genetics beyond the loci known for substance use; at two of them, a gene was assigned: *NRP1* (high-confidence) and *CDH11* (FLAMES).

The associations found only in AoU show what diverse whole genomes add. At *FNBP1* in AFR, the associated variants are missing from PAU2 AFR statistics, and fine-mapping with the in-sample LD of the sequenced genomes placed the signal on two intronic variants. The association is suggestive and needs replication in sequenced AFR samples. At *IFIH1*/*GCA* in AMR, a group PAU2 did not include, the risk allele is common in AFR and rare in EUR, so the signal needs local-ancestry analysis and replication in an independent AMR sample. Ancestry-matched LD from tens of thousands of sequenced participants per group also allowed several signals per locus to be fine-mapped in AFR and EAS, where no large LD reference exists, and separated the two *ADH1B* coding variants. The same genomes gave LD scores from 10,000 sequenced participants per group, adjusted for admixture in AFR and AMR, unlike the public references from UK Biobank participants, so that the AMR h^2^_SNP_ (0.18) rests on LD from the same admixed population. Elsewhere, variants present only in the sequenced genomes added little: 21 genome-wide significant variants of the EUR meta-analysis, all at loci tagged by imputed variants. More generally, genetic effects were correlated but not identical between EUR and AFR (0.78), 23 cross-ancestry loci emerged only when groups were combined, and a heterogeneity test on Z scores would have removed rs1229984, whose allele frequency, not effect size, differs between populations. Unlike for depression^20^, multi-ancestry training doubled polygenic prediction accuracy in AFR, consistent with the large AFR sample in PAU2^11^.

AUD defined from health records was more heritable than PAU2 AUD analysed with the same LD scores (observed-scale h^2^_SNP_ = 0.11 versus 0.08) and genetically almost identical to it (r_g_ = 0.93), yet its correlations with other traits shifted in one direction: stronger with low educational attainment, socioeconomic and occupational traits, ADHD and opioid prescriptions, and weaker with drinks per week. A diagnosis in a health record requires health-system contact and documentation, so EHR-based definitions are limited by factors determining health care utilisation^15,16^. Restricting cases and controls to participants with established health-system use left the results unchanged (r_g_ = 0.998), so the shift does not come from controls without access to care. Whether it reflects more severe disorder among diagnosed cases or social gradients in diagnosis can be tested with alcohol phenotypes measured outside the clinic.

The prioritised genes fall into two broad biological groups. Fifteen assigned genes are expressed mainly in the brain, including *DRD2*, *CADM2*, *CSMD3*, *SLC32A1*, *GRIA1* and *MAPT*, consistent with the enrichment of heritability in neuronal, mostly GABAergic, cell types. Postsynaptic gene sets were enriched across many loci, and synaptic terms were enriched among the prioritised genes. This places part of the genetic risk for AUD at the synapse. Seven others are expressed mainly in liver or gut, including *ADH1B*, *GCKR* and *KLB*, the co-receptor of the liver hormone FGF21. Tissue enrichment, which weighs many genes by their specificity, did not detect the liver component, probably because it rests on a few strong loci.

This study provides multiple new loci and genes. Five of the new genes rest on credible sets within a single gene (Supplementary Note 8). *NRXN3* is a known drinks-per-week locus^19^. Its variants have been associated with alcohol dependence, and ethanol changes its expression in rat nucleus accumbens and in human neuronal cells^21–23^. *ACTN2* shares its signal with substance use disorders^24^; its protein, α-actinin-2, binds NMDA-receptor subunits, is enriched in the striatum and, in cell models, reduced the inhibition of these receptors by ethanol^25–27^. *NRP1*, *MARCHF1* and *SPATS2L* have little prior support and are new candidates. *NRP1* encodes neuropilin-1, a receptor for semaphorins and VEGF, and is expressed mainly in liver and gut. In mouse liver, semaphorin-3A signalling through neuropilin-1 in endothelial cells promotes steatosis^28^, so *NRP1* may act through alcohol-related liver disease, one of the diagnoses that define cases, rather than through drinking itself. *MARCHF1* knockout mice have immune and adiposity phenotypes^29,30^ but have not been tested for alcohol phenotypes, and *SPATS2L* has not been studied in relation to alcohol or other drugs. Ethanol-drinking studies in mouse models of these genes would test them directly. The assignments remain predictions: the assigned gene was the nearest gene in 63 of 78 sets and only four rest on a coding variant, so they rank genes for experimental follow-up rather than establish them.

This study has further limitations. EHR-based AUD is underdiagnosed, so controls include undiagnosed cases, reducing statistical power^15^. AoU participants are volunteers recruited largely through health-care organisations rather than a probability sample. Some participants may also have been enrolled in MVP, although this overlap cannot be checked. We therefore corrected the meta-analyses for the correlation between the statistics of the two studies. This removed four loci in EUR, six cross-ancestry loci and nine new loci that were significant without correction. The same overlap may inflate the polygenic score associations, because MVP is part of the PAU2 training data. The EAS and SAS groups were limited. Rare-variant tests, with 30,569 cases, were underpowered. In-sample LD covers only the AoU component of each meta-analysis. Thus, at signals as strong as those in the *ADH* cluster (|Z| up to 34), small LD differences between studies may appear as additional credible sets.

In summary, combining diverse whole-genome data with health records provided an independent test of published AUD loci, uncovered novel associations at variants missed by imputation, and provided ancestry-matched LD for fine-mapping. Larger sequenced, diverse samples, with AUD measured both in and outside the clinic, will be needed to replicate these new loci and to resolve the ancestry-specific signals.

## Methods

### All of Us Research Program and ethics

We used the AoU Controlled Tier Curated Data Repository v9, with short-read WGS (Illumina NovaSeq 6000, DRAGEN; allele-count/allele-frequency threshold (ACAF) call set, GRCh38) and EHR, survey and physical-measurement data^13,14^. All participants provided informed consent and the program is overseen by the All of Us Institutional Review Board. Analyses used de-identified data in the Researcher Workbench under the AoU Data Use and Registration Agreement.

### Phenotypes

AUD cases had at least one condition occurrence of the standard SNOMED CT concepts equivalent to ICD-9-CM or ICD-10-CM codes for AUD (303.x, 305.0x; F10.x) or alcohol-induced conditions, or a prescription for disulfiram or acamprosate (Supplementary Table 1). Controls reported ever consuming alcohol and had no AUD diagnostic code and no prescription for disulfiram, acamprosate or naltrexone. Participants prescribed naltrexone without another case criterion were excluded from both cases and controls to avoid confounding with opioid use disorder. A refined phenotype, AUD-R, restricted cases and controls to participants with ≥ 1 inpatient visit or ≥ 2 outpatient visits in different calendar months. AUD was the pre-specified primary phenotype, whereas AUD-R was used for sensitivity analyses.

### Samples and variants

Participants were analysed in five genetically inferred AoU ancestry groups (EUR, AFR, AMR, EAS, SAS). Within each group, ancestry outliers (>3 s.d. from the centroid based on Mahalanobis distance across 10 principal components (PCs)) were removed as described in the Population Grouping via Mahalanobis Distance (POP-MaD) pipeline^31,32^. Ten PCs were computed within each group using FlashPCA2^33^ on LD-pruned array genotypes from unrelated participants (kinship ≤ 0.1^14^). Within-ancestry related individuals and ancestry outliers were projected onto the PC space (Supplementary Fig. 1, Supplementary Table 2), and related participants were retained. Participants with sex-chromosome aneuploidy (DRAGEN-inferred ploidy other than XX or XY) were excluded.

REGENIE step 1 used array variants with MAF ≥ 1%, missingness ≤ 5% and Hardy–Weinberg P > 10^−15^. Step 2 used the ACAF WGS call set, filtered within each ancestry group (genotype missingness ≤ 5%, MAF ≥ 1%, Hardy–Weinberg P > 10^−15^, sample missingness ≤ 5%). Filtering was ancestry-specific because a MAF filter on the pooled sample removes variants common in only one group, such as rs671 (*ALDH2*2*; Supplementary Note 2).

### Association analysis

REGENIE v4.0^34^ was run within each ancestry group. Step 1 fitted a whole-genome ridge regression model for AUD and AUD-R. Step 2 used logistic regression with approximate Firth correction for variants with P < 0.05^35^, reporting allele frequencies and counts separately in cases and controls. Covariates were PCs 1–10, DRAGEN sex ploidy, age at the sampling date and a zip3-level deprivation index^36^. Per-variant N_eff was calculated as 4/(1/N_cases_ + 1/N_controls_) from the counts of each variant. A GWAS of all five groups pooled was run as a secondary analysis, using the same models, with trans-ancestry PCs computed and variant filters applied to the pooled sample (Supplementary Note 2).

### Harmonisation and meta-analysis

AoU and PAU2 variants were matched on GRCh37 position and alleles, after liftover of AoU positions (UCSC hg38ToHg19). AoU variants with fewer than 20 minor-allele copies in cases or in controls were excluded^20^ (removing 23% of variants in EAS and 46% in SAS; none in other groups). PAU2 AUD summary statistics (EUR, AFR, and EAS; without UKB AUDIT-P) were used as released^11^.

Meta-analyses used METAL^37^ with the sample-size-weighted Z-score scheme, genomic control off and heterogeneity statistics. EUR, AFR and EAS were each meta-analysed with the matching PAU2 dataset; the cross-ancestry meta-analysis combined these three meta-analyses with AoU AMR, weighting each by its summed N_eff, which is equivalent to a one-stage meta-analysis of all cohorts. PAU2 released AUD summary statistics for EUR, AFR and EAS only. Its Latin American sample (MVP) is included only in its cross-ancestry PAU statistics, so AMR was represented by AoU alone. AoU SAS was excluded from cross-ancestry analyses (Supplementary Table 10). The Middle Eastern-like group was excluded from all analyses, as 1KG has no matching population and the AoU sub-sample is too small to calculate an LD reference. The AoU-only cross-ancestry meta-analysis (EUR, AFR, AMR and EAS) used inverse-variance weighting of log odds ratios. Three sensitivity analyses changed one input at a time: we repeated the cross-ancestry meta-analysis without AoU AMR (Supplementary Table 10); repeated all analyses using AoU AUD-R instead of AUD (Supplementary Table 14); and repeated the EUR and cross-ancestry meta-analyses using PAU2 PAU. PAU2 PAU additionally includes UKB AUDIT-P (Supplementary Table 16). Standardised effects were derived as β = Z × s.e., where s.e. 1/√(2p(1−p)(N + Z²))^38^.

The AoU–PAU2 LDSC cross-trait intercept (c) captures correlations between the null statistics of the two studies due to shared participants or confounding. Each AoU + PAU2 meta-analysis Z score was corrected using Z/√(1 + 2c√(w_1_w_2_)/(w_1_+w_2_))^39^, where w is the expected N_eff of each study for variants present in both studies. No correction was applied otherwise. For cross-ancestry meta-analyses, each input had its own c, except AoU AMR. The null variance was the weighted mean of the variance inflations of the inputs. Corrected results were primary and used in all subsequent analyses. Only loci significant after correction proceeded to fine-mapping and gene prioritisation. Uncorrected results and the OVERLAP option in METAL, a conservative alternative, were examined as sensitivity analyses (Supplementary Note 3).

Variants were removed for heterogeneity only when Cochran’s Q was significant (P < 5 × 10^−8^) both in METAL and in a re-test of standardised effects with inverse-variance weights. METAL compares Z scores, which also differ with allele frequency. Variants that METAL flagged but could not be re-tested were also removed (Supplementary Note 5).

### Independent loci and comparison with published results

Genome-wide significant variants were clumped with PLINK 2.0 (P < 5 × 10^−8^, 500 kb, r^2^ = 0.1)^40^ and the clump lead variants were analysed with GCTA-COJO^41^ (stepwise selection, P < 5 × 10^−8^), using 1KG high-coverage LD references^42^ for consistency with PAU2. Cross-ancestry analyses used the EUR reference, and genome-wide significant variants outside every locus were listed separately (*ALDH2*/*BRAP*, *FNBP1*). Conditionally independent variants < 1 Mb apart with overlapping clumps formed one locus. A clump lead not selected by COJO but ≥ 1 Mb from every selected variant was listed as a separate lead variant (Supplementary Table 12). Loci were defined based on uncorrected statistics and reported when a genome-wide significant variant kept P < 5 × 10^−8^ after correction, in at least one analysis that found the locus; loci found by an AoU-only analysis are unaffected by the correction.

A locus was defined as new versus PAU2 if no variant within 500 kb was genome-wide significant in any of the six PAU2 releases and no PAU2 lead variant lay in that window. New loci were compared with the GWAS Catalog (P ≤ 5 × 10^−8^ within ± 500 kb)^43^ and with a recent multi-ancestry AUD study^12^, counting an association as the same signal if r^2^ ≥ 0.2 with our lead variant in the matching 1KG population, as for LDtrait^44^ (± 1 Mb, r^2^ > 0.2; trait tiers in Supplementary Table 13). They were also compared with PGC-MDD credible sets^20^ (Supplementary Table 12).

### Replication and follow-up

The lead variants reported by PAU2 (85 EUR PAU, 100 cross-ancestry PAU and five ancestry-specific AUD) were looked up by rsID, with alleles checked and without proxies, in the matching AoU GWAS or the AoU-only cross-ancestry meta-analysis; we report direction concordance (one-sided sign test) and the numbers with P < 0.05 and P < 0.05/n. For the AoU-only signals (*FNBP1*, *IFIH1*/*GCA*), association P values within 500 kb were compared with those expected from r^2^ with the lead variant (1KG AFR, AMR), LD partners were looked up in PAU2 AFR, and *IFIH1*/*GCA* was tested in AoU AFR and EUR.

### Heritability and genetic correlation

LDSC 1.0.1^45,46^ was applied with LD scores computed from the genomes of 10,000 unrelated participants per ancestry group (or the whole ancestry group if N < 10,000) using HapMap 3 variants in the GWAS in 1 cM windows. For the admixed AFR and AMR groups, LD scores were adjusted for the first ten PCs (cov-LDSC)^47^. Ancestry-matched Pan-UKB LD scores^48^ gave similar estimates (Supplementary Table 3) and were used for the correlations with other traits. N was set to N_eff, so that observed-scale estimates refer to a 50:50 sample and liability-scale conversion used a sample prevalence of 0.5^49,50^ and the NESARC-III lifetime DSM-5 AUD prevalences (EUR 0.326, AFR 0.220, AMR 0.229, EAS 0.150)^51^. Estimates with N_eff < 5,000 or h^2^ Z < 2 were not interpreted. Cross-ancestry genetic correlations were estimated with Popcorn^52^ (regression estimator, LD scores per population pair from 1KG high-coverage genomes^42^, MAF ≥ 5% in both, MHC excluded), without the LDSC N filter (Supplementary Note 9, Supplementary Table 7).

Genetic correlations with other traits were estimated with LDSC for AoU AUD, the AoU + PAU2 meta-analysis and PAU2 AUD. The traits were the comparison traits of PAU2^11^ (Supplementary Table 8) and, as in PGC-MDD^20^, OpenGWAS traits^53^ associated with our lead variants (P < 1 × 10^−5^) that passed pre-specified filters (Supplementary Note 4). FDR (Benjamini–Hochberg^54^) was computed within each AUD dataset and trait set. AoU and PAU2 estimates were compared with a z test (Supplementary Note 4).

To compare AUD with AUDIT-P, the AUDIT-P Z was derived from PAU2 PAU EUR by subtracting the AUD contribution, Z_AUDIT-P_ = (Z_PAU_√N_PAU_ − Z_AUD_√N_AUD_)/√(N_PAU_ − N_AUD_), and at each of the 154 lead variants present in both PAU2 files the standardised AUDIT-P effect was compared with k times the AUD effect (k = 0.548, from the 101 lead variants at shared loci; Bonferroni threshold 0.05/154).

### Rare-variant gene-based tests

Coding variants (gnomAD and AoU maximum allele frequency < 1%) were annotated with the AoU Variant Annotation Table (canonical transcripts), and variants with alternative-allele frequency ≤ 1% in the analysed samples were tested. Masks of predicted loss of function, SpliceAI > 0.5^55^, missense with REVEL > 0.5^56^, their union, other missense, in-frame indel and synonymous variants were formed in four frequency bins (singletons, ≤ 0.01%, ≤ 0.1% and ≤ 1%). Within ancestry groups, they were tested (burden, SKAT, SKAT-O, ACAT-V and ACAT-O) with REGENIE step 2, using the GWAS step 1 predictions and covariates, and with SAIGE-GENE+ (burden, SKAT and SKAT-O)^57^. EUR, AFR, AMR and EAS were meta-analysed with REMETA^58^ and Meta-SAIGE^59^ (tests and settings in the legend of Supplementary Fig. 9). Significance followed Genebass^60^ (burden P < 6.7 × 10^−7^, other tests P < 2.5 × 10^−7^), and a cross-ancestry association required significance in both methods. For AUD, the analyses gave 3.1 million REGENIE and 4.3 million SAIGE-GENE+ P values (gene × mask × frequency bin × test) within the five groups, and 0.81 million REMETA and 0.36 million Meta-SAIGE P values across groups, in 18,090–19,673 genes per analysis. The synonymous mask served as the calibration control.

### Fine-mapping

Fine-mapping used the complete METAL fixed-effect output of the AoU + PAU2 EUR, AFR and EAS meta-analyses, in regions of the genome-wide significant loci ± 50 kb (merged where overlapping; MHC excluded); results are reported for the regions of loci significant after correction. The primary analysis used SuSiE-RSS^61,62^, allowing up to ten causal variants per region, with the region median N, fixed residual variance, up to 500 iterations and 95% credible sets with purity ≥ 0.5. We applied PolyFun priors^63^, estimated using L2-regularised stratified LDSC with 187 baseline-LF 2.2 annotations and UKB LD scores.

Priors were fitted to the EUR meta-analysis, with odd and even chromosomes estimated separately, then applied to all three groups. This approach follows PGC-MDD^20^, which also used EUR-derived priors in its diverse-ancestry analysis, because annotation LD scores were available only for EUR. Variants without a prior were assigned the region median. In-sample LD was computed from unrelated AoU participants in each matching group (EUR 50,000, AFR 30,000, EAS 12,068).

Variants had to be present in both studies (the LD reference contains AoU variants only) and to have N ≥ 0.8 times the region maximum^20,64^, and MAF ≥ 0.5% in the LD sample; Z scores were aligned to the alleles of the LD reference. Credible sets whose strongest variant had |Z| < 3, which lack marginal support, were not reported. Pre-specified positive control variants with established functional effects at known loci were *ADH1B* rs1229984, *GCKR* rs1260326, *SLC39A8* rs13107325 and *FTO* rs1421085 (EUR), rs2066702 (AFR) and rs671 (EAS). Exploratory cross-ancestry fine-mapping used SuSiEx^65^ with the EUR, AFR and EAS meta-analyses, AoU AMR and the AoU LD of each group, with uniform priors and up to five signals per region (Supplementary Note 6). SuSiE-RSS was also fitted to each AoU GWAS alone, with all variants of the region, the in-sample LD of the group and uniform priors. This is the only within-group fine-mapping of AMR, for which PAU2 released no summary statistics.

### Gene mapping and prioritisation

Credible-set variants were annotated with Ensembl VEP^66^, AlphaMissense^67^, SpliceAI and CADD^68^. We used QTL panels and reference data from multiple tissues (brain, liver, gastrointestinal tract, endocrine tissues, blood and plasma, Supplementary Table 25) because several AUD genes act outside the brain^10^. A gene was mapped positionally if its body contained all variants of a 95% credible set^20^ or if credible-set variants with a combined posterior probability ≥ 0.5 lay in enhancers linked to it by ABC^69,70^ or ENCODE-rE2G^71^ in brain, neural, astrocyte or liver biosamples.

Colocalisation with the expression, splicing and plasma-protein QTLs of eQTL Catalogue release 8^72^ used ColocBoost^73^, with the AUD meta-analysis as the focal trait, and coloc-SuSiE^74^ against fine-mapped QTL sets (PP4/(PP3 + PP4) > 0.8). A gene was colocalised if either method supported it (settings in Supplementary Note 6).

SMR^38^ used eQTL, sQTL, mQTL, caQTL and plasma pQTL panels, with Bonferroni correction within each panel. HEIDI results are reported but were not used as a filter (Supplementary Note 6).

FUSION^75^ used 32 expression, splicing and protein weight panels, including GTEx v8^76^ and ARIC plasma proteins^77^. Bonferroni correction was applied across all features. FOCUS^78^ generated 90% credible gene sets. Gene-level tests used MAGMA^79^ (35 kb upstream, 10 kb downstream), H-MAGMA^80^ with brain Hi-C maps, and PoPS^81^ (leave-one-chromosome-out).

High-confidence genes followed the three criteria of PGC-MDD^20^. Criterion 1 was a credible set within the gene body. Criterion 2 was TWAS P < 3.69 × 10^−8^ outside the MHC, FOCUS PIP > 0.5 in the 90% credible gene set for the same tissue model, and colocalisation. Criterion 3 was a plasma proteome-wide association at the same threshold with colocalisation. SMR plus colocalisation defined a QTL-supported tier. FLAMES^82^ (v1.1.3; default model, combined with PoPS) was applied to each EUR credible set with its single-effect posterior probabilities, MAGMA gene and tissue-relevance scores and variant annotations, and named a gene when it scored highest in the locus with an estimated cumulative precision ≥ 0.75. Each credible set was then assigned the first of: the gene of a protein-altering or splice variant with posterior probability ≥ 0.5; the FLAMES gene if it was also a high-confidence, QTL-tier, colocalising or enhancer-linked gene of the set; the high-confidence gene(s) of the set; the FLAMES gene; or the protein-coding gene with the most lines of colocalisation, QTL-tier and enhancer evidence (no assignment when tied). Protein-altering or splice (SpliceAI ≥ 0.2) variants with posterior probability ≥ 0.1 were listed as coding evidence (Fig. 5c). Assigned genes were called brain-biased or liver/gastrointestinal-biased when their highest GTEx v8 expression in brain regions exceeded four times that in liver and gut tissues, or vice versa. Candidate genes of each credible set were tested in the AoU rare-variant results of the matching ancestry group, combining the functional masks, frequency bins and tests of each gene with the Cauchy combination test^83^ (synonymous mask as negative control; Bonferroni over genes). Earlier evidence for the high-confidence genes at loci not reported by PAU2 was collected as described in Supplementary Note 8.

### Tissue and cell-type enrichment

As in PGC-MDD^20^, the specificity of each protein-coding gene in each tissue or cell type (its expression divided by its summed expression over all types) was computed in GTEx v11 tissues^76^, mouse nervous-system cell types^84^, human brain superclusters and clusters^85^, whole-mouse-brain classes and subclasses^86^ and, as an exploratory analysis, the Allen Human and Mammalian Brain Atlas basal ganglia taxonomy^87^; the 10% most specific genes of each type formed its gene set. Enrichment was tested with MAGMA competitive gene-set analysis^79^ (gene windows 35 kb upstream and 10 kb downstream; MAF ≥ 1%; 1KG EUR reference [1000G2015]; one-sided) and with stratified LDSC^88,89^, adding the variants within 100 kb of each gene set to the baseline v1.2 model (one-sided P of the annotation coefficient). Open chromatin of 42 human brain cell subclasses^90^ was tested with stratified LDSC, adding the union of all brain candidate cis-regulatory elements as a control annotation. The AoU + PAU2 EUR meta-analysis was the input, and the cross-ancestry meta-analysis was also used in MAGMA; P values were corrected with the Benjamini–Hochberg FDR within each dataset and method (Supplementary Table 21).

### Pathway and drug-target gene sets

Pathway enrichment was tested with MAGMA competitive gene-set analysis^79^ of the Gene Ontology sets and canonical pathways of MSigDB 2026.2^91,92^, with 10–1,000 genes per set and Benjamini–Hochberg FDR within each collection. The EUR and cross-ancestry meta-analyses and PAU2 EUR alone were tested. Each significant set was tested again with each contributing locus removed in turn (Supplementary Note 7). As in PGC-MDD^20^, the prioritised genes were tested for over-representation in SynGO 1.3 synaptic terms^93^, against brain-expressed genes, and in MSigDB sets, against protein-coding genes. Three lists were tested: all assigned genes, assigned genes without those assigned by FLAMES alone, and high-confidence genes. Drug-target gene sets from DGIdb^94^ and ChEMBL^95^, as compiled by DRUGSETS^96^, were tested with MAGMA, conditioned on all druggable genes. Drug classes of the Anatomical Therapeutic Chemical classification were tested with a one-sided Mann–Whitney test of the drug statistics against those of all other drugs^97,98^ (Supplementary Note 7).

### Polygenic scores

Polygenic scores were evaluated in AoU with weights from PAU2 alone, as in the leave-target-cohort-out design^20^: PAU2 AUD EUR, or a METAL meta-analysis of PAU2 AUD EUR, AFR and EAS^11^. Targets were unrelated AoU participants of the EUR, AFR, AMR and EAS groups. Training variants were autosomal, biallelic, strand-unambiguous SNVs that passed quality control in the target group, matched on GRCh37 position and alleles, with N_eff ≥0.8 times the maximum and MAF > 0.05 (> 0.10 for scores applied across ancestries). Weights came from clumping and thresholding (r^2^ = 0.1 within 500 kb, or 250 kb across ancestries; 1KG EUR; P-value thresholds from 5 × 10^−8^ to 1), SBayesR^99^ and SBayesRC^100^ (GCTB 2.5.5; UKB EUR HapMap 3 LD reference; baseline-LD v2.2 annotations for SBayesRC) and the COJO-selected variants. Scores were standardised to the controls. We report the odds ratio per s.d., the AUC, and Nagelkerke and liability-scale^101^ R^2^ beyond a model with PCs 1–10 (population prevalence 0.103, with 0.20 and 0.30 as sensitivity values; 95% CI from 100 bootstraps), and the odds ratios of the top versus the bottom decile and centile (Supplementary Table 24). Likewise, ancestry groups were compared by clumping and thresholding at the best P threshold of each group, and at P ≤ 0.05 in EUR.

Software versions are listed in Supplementary Table 25.

## Data availability

AoU individual-level data are available to registered researchers through the AoU Researcher Workbench (https://www.researchallofus.org). Summary statistics of the AoU GWAS are available at Zenodo (https://doi.org/10.5281/zenodo.24951651) and those of the AoU + PAU2 meta-analyses at https://doi.org/10.5281/zenodo.24951655, in accordance with the AoU Data and Statistics Dissemination Policy. The AoU LD scores are available at https://doi.org/10.5281/zenodo.24951662 and the analysis code at https://doi.org/10.5281/zenodo.24979867. PAU2 summary statistics were obtained from the release by the authors (https://medicine.yale.edu/lab/gelernter/stats/). The GWAS Catalog, 1KG, Pan-UKB LD scores and LDlink are publicly available.

## Code availability

All analysis code is available at https://github.com/masoudedi/multiancestry_aud_gwas and archived at Zenodo (https://doi.org/10.5281/zenodo.24979867).

## Acknowledgements

We gratefully acknowledge the All of Us participants for their contributions, without whom this research would not have been possible. We also thank the National Institutes of Health (NIH) All of Us Research Program for making the participant data available for this study.

This work was supported by the National Institute on Alcohol Abuse and Alcoholism (NIAAA) of the NIH under award numbers P50AA022537 (Center Principal Investigator: Miles; Project 5 Lead: B.P.R.) and K25AA030072 (T.H.N.). The application of the POP-MaD pipeline was supported by the National Institute of Mental Health under award number R21MH137508 (R.E.P. [PI], M.S., B.T.W.). The content is solely the responsibility of the authors and does not necessarily represent the official views of the NIH.

## Author contributions

M.E. conducted all analyses other than the POP-MaD principal component analyses, interpreted the results, and drafted the manuscript. B.P.R., T.H.N., and S.A.B. conceived and designed the study and secured funding. M.S., R.E.P. and B.T.W. conceived, conducted, and interpreted inferred AoU POP-MaD ancestry groups. All authors critically reviewed and revised the manuscript. All authors approved the final version of the manuscript.

