## Supplementary Information for "Whole-genome sequencing in a diverse US cohort expands the genetic architecture of alcohol use disorder"

Contents: Supplementary Notes 1–9, Supplementary Figures 1–10, Supplementary Tables 1–25 (one Excel workbook, one tab per table), Supplementary References. All methods are described in the Methods of the main article.

**Abbreviations.** AoU, All of Us Research Program; AUD, alcohol use disorder; AUD-R, AUD restricted to participants with established health-system use; PAU, problematic alcohol use; PAU2, Zhou et al. 2023[1]; EUR, AFR, AMR, EAS, SAS, the AoU genetically inferred European-, African-, admixed American-, East Asian- and South Asian-like ancestry groups; N_eff, effective sample size; GWS, genome-wide significant ($P < 5 \times 10^{-8}$); LD, linkage disequilibrium; LDSC, LD score regression.

---

### **Supplementary Notes**

#### Supplementary Note 1. Test-statistic inflation in the All of Us GWAS

Test statistics in the three large AoU groups were consistent with polygenic signal rather than confounding. With LD scores from AoU genomes of the same group, the LDSC intercept was 1.033 (s.e. 0.007) in EUR and 1.042 (s.e. 0.007) in AMR, and the attenuation ratio, the share of the mean $\chi^2$ inflation attributable to the intercept, was 0.20 and 0.37 ($\lambda_{GC}$ = 1.15 and 1.10; Supplementary Table 3, Supplementary Fig. 2). In AFR, where the polygenic signal is weakest ($h^2_{SNP}$ not distinguishable from zero), the intercept (1.051) accounted for most of the modest inflation ($\lambda_{GC}$ = 1.07; attenuation ratio 0.75). EAS and SAS, with 270 and 96 cases respectively, were deflated ($\lambda_{GC}$ = 0.93 and 0.86). Estimates with Pan-UK Biobank LD scores were similar (EUR intercept 1.025, AMR 1.029, AFR 1.051).

#### Supplementary Note 2. GWAS of all AoU participants pooled, and pooled variant quality control

A GWAS of all participants pooled across ancestry groups (same REGENIE models, pooled principal components and the pooled variant list, 13.69 million variants; N_eff = 114,012) identified 10 loci (Supplementary Table 4). Eight overlap loci of the main analyses: *ADH1B* (rs1229984, $P = 2.8 \times 10^{-95}$), *KLB*, *BSN*, *KIF26A* and chromosome 1p31, known from PAU2, and *TTLL7*, *PPP1R3B* and the MHC near *TRIM15*/*TRIM26*, among the loci not reported by PAU2. *CSTF3* (rs7929507, $P = 6.2 \times 10^{-9}$) and *NARF* (rs9913299, $P = 2.9 \times 10^{-8}$) were significant only in the pooled analysis and are not counted among the loci of the main text.

Variant quality control on the pooled sample removes variants that are common in only one group. On chromosome 12, a pooled MAF ≥ 1% filter would have removed 36.5% of the

SNVs common in AFR, 16.9% of those common in EAS and 13.9% of those common in SAS (4.6% in EUR and AMR). A pooled filter also removes rs671 (*ALDH2*2*; frequency 0.17 in EAS, 0.54% in the pooled sample); with ancestry-specific filtering it is tested in AoU EAS (frequency 0.160), and the EAS meta-analysis gives $P = 1.5 \times 10^{-32}$ (PAU2 alone $2.7 \times 10^{-28}$; $I^2 = 0$). The main analyses therefore use ancestry-specific quality control.

### Supplementary Note 3. Correlation between AoU and PAU2 test statistics

Using AoU LD scores, the LDSC cross-trait intercept (c) between AoU and PAU2 AUD was 0.055 (s.e. 0.008) in EUR and 0.038 (0.006) in AFR. Estimates using Pan-UK Biobank LD scores were 0.049 (0.009) in EUR and 0.039 (0.007) in AFR; the estimates using 1000 Genomes EUR and Pan-UK Biobank EAS LD scores were 0.034 and 0.011 (0.005), respectively. A positive intercept indicates correlated null statistics between studies, potentially due to sample overlap or shared confounding. Because the correction addresses both sources, the corrected meta-analyses are presented as the primary results. The EUR meta-analysis had an LDSC intercept of 1.136 (s.e. 0.015; attenuation ratio 0.16), 0.048 higher than the N_eff-weighted mean of the individual study intercepts (1.088). This excess was close to the 0.039 inflation expected from the cross-trait intercept, suggesting that the additional inflation was largely consistent with correlated null statistics between AoU and PAU2.

In EUR, the known-correlation correction ($c = 0.055$) increased the null variance of the meta-analysis Z-scores by a factor of 1.039 for variants present in both studies; variants present in only one study were unaffected. This reduced the number of GWS variants from 6,808 to 5,509. Of the 91 loci identified before correction, 87 retained at least one GWS variant. *RABGAP1L*, *NAALADL1*, *SPPL3* and *ADCY2* were significant only before correction (corrected $P = 5.4 \times 10^{-8}$–$8.8 \times 10^{-8}$). Using the Pan-UK Biobank intercept retained the same 87 loci, whereas the 1000 Genomes intercept retained 89.

The METAL OVERLAP option retained 84 of the 91 loci; seven were no longer significant: *RABGAP1L*, *CREB3L1*, *NAALADL1*, *SPPL3*, *CELF4*, *ADCY2* and *CSMD3* ($P = 5.2 \times 10^{-8}$–$1.1 \times 10^{-7}$). Its estimated correlation (0.06–0.075) exceeded the LDSC cross-trait intercept, potentially reflecting shared polygenic signal among variants with $|Z| < 1$ used for its estimation. This may result in a more conservative correction. For AUD-R EUR, 91 of 96 loci remained GWS with both LDSC and METAL corrections. In AFR ($c = 0.038$), *TMEM38A* remained at the GWS threshold after correction ($P = 4.99 \times 10^{-8}$; $5.01 \times 10^{-8}$ using the Pan-UK Biobank intercept), but not for AUD-R ($P = 7.4 \times 10^{-8}$) (Supplementary Table 15).

The cross-ancestry meta-analyses combine the EUR, AFR and EAS meta-analyses, each inflated by its own intercept, with AoU AMR, which has no PAU2 partner. The EAS intercept, 0.011, comes from the Pan-UK Biobank LD scores, because with AoU LD scores the AoU EAS heritability estimate was negative. The null variance of the cross-ancestry Z is the mean of these inflations weighted by the per-variant weights of the inputs: 1.000–1.039 among genome-wide significant variants (median 1.036). After correction, 101 of the 107 cross-ancestry loci keep a genome-wide significant variant (excluding *CELF4*, which remains a EUR locus, *TCF20*, *POR*, *TMEM170B*, *ZBTB20* and *STK33*), as do 103 of the 110 AUD-R cross-ancestry loci. Adding AoU AMR gains 12 loci and loses five after correction (14 and eight before correction), and of the PAU meta-analyses 99 of 111 EUR and 106 of 114 cross-ancestry loci remain significant (Supplementary Tables 10 and 16).

Of the 45 loci not reported by PAU2 (Table 2), 36 remain genome-wide significant in at least one analysis; these are the loci reported and discussed in the main text. They include the three loci found by AoU-only analyses (*FNBP1*, *IFIH1/GCA* and *TTLL7*), which the correlation with PAU2 cannot affect. Three of the 36 lie at the threshold: *CELF4*, *NAALADL1* and *TMEM38A* (corrected $P = 4.8$–$5.0 \times 10^{-8}$). The other nine are *SPHKAP*, *TCF20*, *XPO1*, *SLC39A10*, *TMEM170B*, *ZBTB20*, *SPPL3*, *STK33* and *ADCY2*. Their uncorrected P ranged from $3.5 \times 10^{-8}$ to $4.9 \times 10^{-8}$ and their corrected P from $6.0 \times 10^{-8}$ to $8.8 \times 10^{-8}$ (Supplementary Tables 12 and 15). With Pan-UK Biobank intercepts, 35 of 45 loci were retained, and TMEM38A was no longer GWS.

Fine-mapping, colocalisation and FLAMES use the uncorrected Z scores of the regions, which the correction divides by an almost constant factor; they are reported for the regions that contain a locus significant after correction (93 EUR credible sets; the four sets at *RABGAP1L*, *ADCY2*, *NAALADL1* and *SPPL3* are listed in Supplementary Tables 17 and 19 with a flag). TWAS, PWAS and SMR P values were recomputed from the corrected Z before their thresholds (TWAS $Z/\sqrt{v}$; SMR from the eQTL z and the corrected GWAS z): in EUR, 148 of the 162 non-MHC TWAS genes and 176 of the 193 SMR genes remain significant, and no gene assignment changes.

### Supplementary Note 4. Genetic correlations of AoU AUD with other traits

The comparison traits of PAU2 were taken from the same or the closest public study (Supplementary Table 8). For the OpenGWAS screen, as in PGC-MDD, the 191 lead and conditionally independent variants of all AUD analyses were looked up in OpenGWAS ($P < 1 \times 10^{-5}$). Of the 4,816 datasets found, 1,090 passed filters that were fixed before any $r_g$ was computed. A dataset had to be of EUR or AFR ancestry, with $N \geq 20,000$ and, for case–control traits, at least 1,000 cases. Molecular and imaging traits were excluded, and the largest dataset of each trait was kept. Estimates for AoU AUD and PAU2 AUD were compared with $z = (r_{g,AoU} - r_{g,PAU2})/\sqrt{(s.e._{AoU}^2 + s.e._{PAU2}^2)}$.

Among the traits whose genetic correlations with PAU were reported by PAU2, AoU AUD was genetically correlated with smoking initiation ($r_g = 0.61$, 95% CI [0.54–0.67]), drinks per week (0.59, [0.51–0.66]), ADHD (0.59, [0.49–0.70]), opioid medication use (0.49, [0.40–0.59]), number of sexual partners (0.40, [0.33–0.47]), neuroticism (0.31, [0.24–0.38]) and schizophrenia (0.30, [0.23–0.38]), and negatively with educational attainment (−0.50, [−0.56 to −0.44]) and intelligence (−0.45, [−0.51 to −0.38]), but not with cancer of the digestive organs (−0.01, [−0.20 to 0.18]) (Fig. 4c, Supplementary Table 8). Across the 34 traits, AoU AUD correlations tracked those published for PAU ($r = 0.88$). Compared with

PAU2 AUD analysed in the same way, 9 of the 34 correlations differed (FDR < 0.05). Five were stronger for AoU AUD, in the same direction: low educational attainment (−0.50 versus −0.31), lower intelligence and cognitive performance (−0.45 versus −0.26 and −0.27), ADHD (0.59 versus 0.35) and opioid medication use (0.49 versus 0.31). Three adiposity traits, body mass index, waist circumference and obesity class 1, were weakly positively correlated with AoU AUD (0.08 to 0.09) and weakly negatively with PAU2 AUD (−0.04 to −0.07). The correlation for drinks per week was weaker for AoU AUD (0.59 versus 0.72).

In the OpenGWAS screen, AoU AUD was genetically correlated (FDR < 0.05) with 587 of the 1,023 traits with interpretable estimates (439 positively and 148 negatively), led by alcohol-related diagnoses in other cohorts ($r_g$ = 0.84–0.93) and, negatively, by age at completing full-time education, age at first sexual intercourse and household income (−0.54 to −0.59; Supplementary Table 9, Supplementary Fig. 4b). Across these traits, the correlations of AoU AUD tracked those of PAU2 AUD ($r = 0.90$; Supplementary Fig. 4a); where the two differed (128 traits, FDR < 0.05), the AoU correlation was the stronger in 120, mostly for educational, socioeconomic and occupational traits.

#### Supplementary Note 5. Heterogeneity filtering, and heterogeneity driven by allele frequency at rs1229984

The heterogeneity filter removed a variant only when Cochran’s Q was significant ($P < 5 \times 10^{-8}$) both in METAL and in a re-test of standardised effects with inverse-variance weights (Methods). The re-test uses the Z score, N and allele frequency of each study. A variant flagged by METAL was also removed when these values did not reproduce the Z and Q statistics of METAL or when allele frequencies were missing. Variants with $I^2 > 50\%$ were flagged but kept. Variants with N_eff below 15% of the total were also flagged but kept, because removing them would exclude all AoU-only variants from the EUR and EAS meta-analyses.

For *ADH1B* rs1229984, the EUR meta-analysis showed apparent heterogeneity between AoU (log-OR −0.544, s.e. 0.035; T-allele frequency 0.051; $P = 3.3 \times 10^{-56}$) and PAU2 ($Z = -30.5$; T-allele frequency 0.034; $I^2 = 86.5\%$; Q P = 0.0065). However, their standardised effects were nearly identical (−0.206 and −0.203, respectively). Specifically, $Z/\sqrt{N}$ for rs1229984 in AoU was 1.23 times that in PAU2, consistent with the 1.21-fold difference expected from the allele-frequency difference alone.

Across ancestries, the T-allele frequencies for rs1229984 were 0.037 (EUR), 0.011 (AFR), 0.60 (EAS) and 0.060 (AMR). METAL reported substantial heterogeneity ($Q = 113.1$, $P = 2.4 \times 10^{-24}$; $I^2 = 97\%$), which would lead PAU2's heterogeneity filter to exclude the variant. However, heterogeneity was much lower when assessed using standardised effects (EUR −0.203, AFR −0.181, EAS −0.149 and AMR −0.216; $Q = 11.3$, 3 d.f., $P = 0.010$). In the AoU-only inverse-variance meta-analysis, which tests heterogeneity in log-ORs, Phet = 0.28. Under our two-scale rule, rs1229984 was retained and remained the cross-ancestry lead ($P = 1.9 \times 10^{-285}$ after correction). *SLC39A8* rs13107325 (missense) was also retained.

*KLB* rs9991733 showed an opposite effect in AFR compared with the other ancestries. It passed the primary meta-analysis despite significant heterogeneity (METAL Phet = $1.8 \times 10^{-7}$), but was excluded from the three-group and AUD-R meta-analyses, where both heterogeneity tests rejected it (Phet,std = $8 \times 10^{-9}$). The *KLB* lead variant, rs13146907, was unaffected (Supplementary Table 11).

### Supplementary Note 6. Cross-ancestry fine-mapping and the lines of evidence for gene prioritisation

SuSiEx used the EUR, AFR and EAS meta-analyses and AoU AMR, because PAU2 has no AMR sample. It reported 95% credible sets with purity $\geq 0.5$. A population was considered to carry a signal if its SuSiEx posterior probability was at least 0.8. Sets with $|Z| < 3$ in every population were not reported. SuSiEx identified 113 credible sets across 103 regions, with a median of 15 variants and 13 single-variant sets (Supplementary Table 18). Most sets (71) were carried by EUR alone, which reflects its larger sample size. Thirty-seven were shared by at least two populations. Five sets were specific to populations other than EUR. These were *ADH1B* rs2066702 and *TMEM38A* in AFR, the *IFIH1*/*GCA* and chromosome 1p34 regions in AMR, and *ALDH2*/*BRAP* in EAS. The AMR set on 1p34 was nearest *PTPRF* and was distinct from the EUR and EAS set at *SZT2*. *ADH1B* rs1229984 formed a single-variant set shared by all four populations. rs2066702 formed a second, AFR-specific signal in the same gene. SuSiEx recovered 80 of the 93 EUR credible sets of the primary fine-mapping. Overall, it did not narrow them (median 14 variants in the matched sets for both methods). Sets shared by two or more populations were more often narrower than the matched EUR set (11 of 24) than wider (4 of 24).

ColocBoost was run for each region–gene pair, with the AUD meta-analysis as the focal trait. The comparison traits were the expression, splicing and plasma-protein QTLs of the gene in eQTL Catalogue release 8 with $P < 10^{-4}$ in the region. LD came from UK Biobank for EUR and from 1000 Genomes for AFR and EAS. A ColocBoost set was assigned to a credible set when the posterior probabilities of the credible set summed to at least 0.5 across its variants. The coloc-SuSiE analysis compared each credible set with fine-mapped sets from the same QTL datasets. It used single-effect posterior probabilities without the functional prior, with $p_1 = p_2 = 10^{-4}$ and $p_{12} = 5 \times 10^{-6}$, and required $PP4/(PP3 + PP4) > 0.8$. SMR significance was set at $P < 0.05$ divided by the number of probes in each panel. HEIDI rejects associations at loci with multiple causal variants, so its results are reported but were not used as a filter. FUSION used default settings, which allow up to half of the SNPs in a model to be missing and require an imputation $r^2$ of at least 0.7.

Colocalisation with expression, splicing or plasma-protein QTL linked 42 of the 93 EUR credible sets to 84 genes (Supplementary Table 19). ColocBoost colocalised 28 sets with 45 genes, and coloc-SuSiE colocalised 23 sets with 44 genes. The two methods agreed on five genes: *ADH1B*, *GPX1*, *LINC01833*, *LINC00216* and *PSMA3-AS1*. Of the 148 genes with TWAS $P < 3.69 \times 10^{-8}$ outside the MHC (Supplementary Table 20), nine were fine-mapped by FOCUS (PIP > 0.5 for the same tissue model). Three of these also colocalised and therefore met criterion 2 (Methods). They were *DRD2* in cerebellar hemisphere and *PPP6C* at reported credible sets, and *ADCY2* at a locus significant only without correction. The only plasma protein significant in the PWAS, ADH7, did not colocalise, so no gene met criterion 3. SMR with colocalisation supported 21 genes beyond the high-confidence genes. They included *GPX1*, *AMT* and *DALRD3* at 3p21, and *ARL17B* and *LRRC37A2* at 17q21. Credible-set variants with a combined posterior probability of at least 0.5 in brain, neural or liver enhancers linked 16 sets to 57 genes. Among them were *SIX3*, *PENK*, *DRD2*, *LRFN5* and *SORL1*. FLAMES named a gene for 66 sets (59 genes), with a median estimated precision of 0.91. In 29 of these sets, the FLAMES gene met one of the three criteria for high-confidence gene classification (Methods).

### Supplementary Note 7. Tissue, cell-type, pathway and drug-target enrichment

#### Tissue and cell-type enrichment

Within the brain, cell types significant in both stratified LDSC and MAGMA were mostly inhibitory neurons (Supplementary Fig. 10, Supplementary Table 21). In mouse brain atlases, these included olfactory-bulb GABAergic types, midbrain and superior colliculus inhibitory neurons, and dentate gyrus granule neurons. In the exploratory human basal ganglia taxonomy, they included olfactory-bulb-like GABAergic types and a LAMP5–CXCL14 interneuron subclass. No glial or vascular cell type was significant in either method.

Among human brain cell-type open-chromatin regions, heritability was additionally enriched in those of cortical excitatory neurons, beyond brain regulatory elements overall. These included layer 4 intratelencephalic neurons ($P = 1.3 \times 10^{-4}$) and layer 6 corticothalamic neurons ($P = 2.5 \times 10^{-4}$). Stratified LDSC estimates from the meta-analysis correlated closely with those from PAU2 alone (0.96–0.99). AoU alone showed no significant tissue or cell-type enrichment.

#### Gene-set, pathway and drug enrichment

Genome-wide gene-set enrichment was performed using MAGMA, with the EUR and cross-ancestry meta-analyses and PAU2 alone as inputs. We tested four MSigDB 2026.2 collections[2]: Gene Ontology (GO) biological process, cellular component, molecular function and human phenotype ontology, in addition to canonical pathways from Reactome, KEGG, WikiPathways, BioCarta and PID. MAGMA competitive gene-set analysis was used[3]. Sets containing 10–1,000 genes with available MAGMA results were tested. FDR was calculated using the Benjamini–Hochberg method[4] separately within each collection. For each set with FDR < 0.05, we performed a leave-one-locus-out analysis to assess whether enrichment depended on a single locus. Genes within 1 Mb of each other were considered part of the same locus. Each locus containing a gene with $P < 10^{-3}$ was removed in turn, and the set was retested. The largest P value across these tests was used to assess enrichment robustness. Over-representation analysis was performed on three prioritised gene lists: all assigned genes, assigned genes supported by evidence other than

FLAMES, and high-confidence genes. SynGO 1.3[5] terms containing at least three input genes were tested against brain-expressed genes using a one-sided Fisher's exact test. When multiple terms contained the same input genes, only the most specific term was included in the FDR correction. MSigDB sets containing 10–1,000 genes were tested against protein-coding genes using a one-sided hypergeometric test, with FDR calculated separately within each collection and gene list. These analyses were considered descriptive because FLAMES uses PoPS, which incorporates pathway membership among its features. Drug-target enrichment was performed using drug gene sets from DRUGSETS[6], which combine DGIdb[7] and ChEMBL[8] targets. MAGMA was used to test the targets of each drug, in a conditional gene-set analysis with the set of all druggable genes as a covariate. Drugs with identical target sets were tested only once, and FDR was calculated using the Benjamini–Hochberg method. ATC classes at levels 3 and 4 containing at least five drugs were tested against all other drugs using a one-sided Mann–Whitney U test, as in PGC-MDD[9]. The resulting AUC represents the probability that a randomly selected drug within an ATC class ranks higher than a randomly selected drug outside that class. FDR was calculated using the Benjamini–Yekutieli method[10] separately within each ATC level. Significant classes were further evaluated using the leave-one-locus-out procedure described above.

Across the four MSigDB collections, 9,990 and 9,992 gene sets passed the size and gene-availability criteria in the EUR and cross-ancestry meta-analyses, respectively (Supplementary Table 22). No GO biological-process set was significant in either analysis.

In the EUR meta-analysis, ten sets had FDR $< 0.05$. Four were synaptic: postsynaptic density membrane ($P = 1.6 \times 10^{-6}$), postsynaptic specialisation membrane ($P = 5.0 \times 10^{-5}$), neuron-to-neuron synapse ($P = 2.1 \times 10^{-4}$) and postsynaptic specialisation ($P = 3.1 \times 10^{-4}$). Three involved nuclear ribonucleoprotein granules, nuclear bodies and ribonucleoprotein granules ($P = 1.0 \times 10^{-5}$ to $1.8 \times 10^{-4}$). These seven sets included 12–36 loci each and retained $P \leq 6.5 \times 10^{-4}$ across the leave-one-locus-out tests. The remaining three sets were ethanol oxidation ($P = 5.8 \times 10^{-7}$), fatty acid omega oxidation and alcohol dehydrogenase (NAD+) activity. All three showed substantial dependence on the *ADH* gene cluster on chromosome 4 ($P = 0.18$–$0.88$ after its removal).

In the cross-ancestry meta-analysis, 15 sets had FDR $< 0.05$. Nine were synaptic, led by postsynaptic density membrane ($P = 4.4 \times 10^{-8}$). These included synaptic and postsynaptic membranes, the postsynapse and the GABAergic synapse ($P = 2.0 \times 10^{-4}$). All nine retained $P \leq 6.0 \times 10^{-3}$ across the leave-one-locus-out tests; postsynaptic density membrane retained $P \leq 6.1 \times 10^{-7}$. Five sets involving ethanol oxidation, omega oxidation, retinol metabolism and alcohol dehydrogenase activity showed dependence on the *ADH* cluster ($P = 0.04$–$0.76$ after its removal). Structural constituent of chromatin ($P = 1.3 \times 10^{-6}$) was driven mainly by the histone gene cluster on chromosome 6p22 ($P = 3.6 \times 10^{-3}$ after its removal).

In PAU2 alone, six sets had FDR $< 0.05$. Four were synaptic, led by postsynaptic density membrane ($P = 5.2 \times 10^{-6}$). Ethanol oxidation ($P = 2.1 \times 10^{-9}$) again depended on the *ADH* cluster, and the sixth set was the nucleolus. Thus, synaptic enrichment was also evident in PAU2 alone, indicating that the signal in the meta-analysis was driven mainly by PAU2.

**Drug-target enrichment.** Drug-target sets included 5,161 unique drugs in EUR and 5,166 in the cross-ancestry meta-analysis (Supplementary Table 23). In EUR, 36 drugs had FDR $< 0.05$, including 12 approved drugs. These mapped to five gene targets or target groups: 27 were dopamine D2 receptor antagonists mapped to *DRD2*; five were PDE4 inhibitors of the rolipram type mapped to *PDE4B*, none of which is approved; two mapped to the *ADH* cluster; and one each mapped to *AQP4* and *MED19*.

In the cross-ancestry analysis, 18 drugs had FDR $< 0.05$, including seven approved drugs. These mapped to *DRD2* (10 drugs), the *ADH* cluster (five) and *PDE4B* (three).

Naltrexone was significant in both EUR (FDR 0.047) and the cross-ancestry analysis (FDR 0.0045). Its enrichment was associated with *ADH1C* (gene $P = 1.7 \times 10^{-18}$ in EUR) and *ANKK1*, both listed as drug targets, rather than the opioid receptor *OPRM1* ($P = 0.09$). Acamprosate and disulfiram were not enriched (FDR $\geq 0.76$). Neither was apremilast, a PDE4 inhibitor that reduced alcohol intake in a clinical study[11] (FDR 0.84).

**ATC class enrichment.** In EUR, three ATC level 3 classes had FDR $< 0.05$: antipsychotics (N05A, 50 drugs, AUC 0.83, FDR $6.7 \times 10^{-13}$), propulsives (A03F, six drugs, AUC 0.96, FDR $9.5 \times 10^{-5}$) and anxiolytics (N05B, 12 drugs, AUC 0.86, FDR $1.8 \times 10^{-3}$). Antipsychotics and propulsives depended on the *DRD2* locus ($P = 0.03–0.98$ after its removal), whereas anxiolytics retained $P = 1.5 \times 10^{-4}$.

In the cross-ancestry analysis, antipsychotics and propulsives were again significant, along with calcium-channel blockers with mainly vascular effects (C08C, 14 drugs, AUC 0.81, FDR $9.1 \times 10^{-3}$). At ATC level 4, dihydropyridine derivatives (C08CA, 13 drugs, FDR $5.0 \times 10^{-3}$) were also significant. Both calcium-channel blocker classes retained $P \leq 4.8 \times 10^{-4}$ across the leave-one-locus-out tests, with the largest P value after removing *CACNA2D1*. No individual anxiolytic or calcium-channel blocker was significant. These class-level findings should therefore be interpreted cautiously.

#### Enrichment of prioritised genes

We tested three lists of prioritised genes. The first included all 73 assigned genes (71 EUR genes, plus *ALDH2* and *BRAP* for the EAS signal). The second included the 49 genes not assigned by FLAMES alone, to assess enrichment independently of genes identified exclusively by FLAMES, which incorporates PoPS and its pathway-related features. The third included the 35 high-confidence genes.

In SynGO, 19 of the 73 assigned genes were annotated, and 14 terms had FDR $< 0.05$. The strongest were process in the synapse (17 genes, $P = 1.0 \times 10^{-5}$), synapse (19 genes, $P = 2.6 \times 10^{-5}$), synapse adhesion between pre- and post-synapse (four genes: *CADM2*, *LRFN5*, *NCAM1* and *SLITRK5*; $P = 4.9 \times 10^{-5}$) and synapse organisation (nine genes, $P = 6.4 \times 10^{-5}$). In the list excluding FLAMES-only genes, ten terms had FDR $< 0.05$, led by synapse organisation (seven genes, $P = 1.6 \times 10^{-4}$). Among the high-confidence genes, seven terms had FDR < 0.01. The strongest was integral component of the postsynaptic membrane, which included *CADM2*, *DRD2*, *NCAM1* and *NRP1* ($P = 1.0 \times 10^{-4}$, FDR $5 \times 10^{-4}$).

In MSigDB, only the full list of assigned genes had sets with FDR < 0.05. These included forebrain development (eight genes, $P = 1.2 \times 10^{-5}$), synapse organisation (11 genes), regulation of trans-synaptic signalling (ten genes), cell junction assembly (ten genes) and distal axon (eight genes). FDR values ranged from 0.025 to 0.038**.**

#### Supplementary Note 8. Earlier evidence for the high-confidence genes at loci not reported by PAU2

Five EUR credible sets at loci not reported by PAU2 lie entirely within the body of one gene and give a high-confidence gene by PGC-MDD criterion 1 (Methods): *NRXN3*, *ACTN2*, *NRP1*, *SPATS2L* and *MARCHF1*. A sixth, *SPPL3*, lies at a locus that is genome-wide significant only without correction for the correlation between AoU and PAU2 statistics (Supplementary Note 3); it is included here for completeness. For each gene we collected genome-wide significant associations with alcohol use, other substance use and psychiatric traits from the GWAS Catalog[12] and LDtrait[13]. As for the new loci (Methods), an association was counted as the same signal when its variant had $r^2 \geq 0.2$ with our locus lead in 1000 Genomes EUR. We also searched PubMed and the phenotype databases of mouse (MGI and IMPC)[14,15], fly and worm for studies of the gene or its orthologues in alcohol, other drugs or behaviour. *NRXN3* and *ACTN2* have the strongest prior support. *SPPL3* is supported mainly through depression and anxiety. *NRP1*, *MARCHF1* and *SPATS2L* have little prior support and are new candidates.

*NRXN3* (neurexin 3) is a drinks-per-week locus in GSCAN, with $P = 1 \times 10^{-11}$ at our lead rs8020365[16]. The locus is therefore new for AUD but not for alcohol consumption. In candidate-gene studies, *NRXN3* variants were associated with alcohol dependence, and the risk allele was associated with lower expression of transmembrane isoforms in the cortex[17]. Other studies associated *NRXN3* variants with smoking[18] and with impulsivity and substance-use problems[19], and the region showed suggestive linkage to opioid dependence[20]. In the nucleus accumbens of alcohol-preferring rats, *Nrxn3* expression differed between rats self-administering ethanol and both water and saccharin controls[21]. *Nrxn3* expression rose in the globus pallidus of mice that developed cocaine appetence[22]. Knock-down of a circular RNA from *Nrxn3* in the rat orbitofrontal cortex increased motivation for sucrose reward[23]. Ethanol at physiological concentrations reduced *NRXN3* isoforms in differentiated human neuroblastoma cells[24]. In mice, presynaptic neurexin-3 controls postsynaptic AMPA-receptor trafficking[25].

The *ACTN2* lead (rs2891794) is in strong LD ($r^2 = 0.89$) with a lead of a multi-ancestry GWAS of substance use disorders ($P = 4 \times 10^{-9}$)[26]. It is in weaker LD ($r^2 = 0.27$) with a smoking-initiation lead[16]. α-Actinin-2, the protein encoded by *ACTN2*, binds NMDA-receptor subunits and is enriched in the striatum[27,28]. In cell models, overexpression of α-actinin-2 reduced ethanol inhibition of recombinant NMDA receptors containing NR1 and NR2A subunits[29].

The *SPPL3* lead (rs4454799) shares its signal with depression ($r^2 = 0.99$)[30], and *SPPL3* is a high-confidence gene for major depression[9,31]. Conjunctional FDR analysis found the locus shared between problematic alcohol use and anxiety disorders ($r^2 = 0.99$ with our lead)[32]; that anxiety GWAS included AoU participants. A drinks-per-week association nearby is in weak LD with our lead ($r^2 = 0.27$, 102 kb)[16]. *Sppl3* knockout mice show increased anxiety-related responses, abnormal depression-related behaviour, and reduced exploration and locomotor activity[33]. SPPL3 cleaves Golgi glycosyltransferases and thereby shapes protein glycosylation[34]. The locus lies next to *HNF1A*, and *SPPL3* was assigned by criterion 1 alone, so a liver mechanism through *HNF1A* cannot be excluded. As the locus is not genome-wide significant after correction (corrected $P = 8.3 \times 10^{-8}$), it needs replication.

*NRP1* (neuropilin 1) has no reported association with alcohol or other substance use. Its lead (rs10080) is an educational-attainment lead ($r^2 = 1.00$)[35]. Male mice heterozygous for an *Nrp1* null allele showed reduced prepulse inhibition[15]. In mice, semaphorin-3A signals through neuropilin-1 in liver sinusoidal endothelial cells and promotes hepatic steatosis[36]. Variation in *SEMA3A*, which encodes a neuropilin-1 ligand, has been associated with comorbid alcohol dependence and major depression in African Americans[37].

*MARCHF1* shares its signal only weakly with smoking initiation ($r^2 = 0.27$)[16]. It is a high-confidence gene for major depression at a credible set about 250 kb away[9]. Its knockout mice have immune phenotypes[14], and females show greater visceral adiposity[38]; no behavioural phenotypes have been reported. *SPATS2L* shares its signal weakly with substance use disorders ($r^2 = 0.21$)[26] and more strongly with schizophrenia ($r^2 = 0.52$)[39]. Our lead is in LD ($r^2 = 0.50$) with a sub-threshold association with alcohol dependence, alcoholic pancreatitis or alcohol-related cirrhosis ($P = 5 \times 10^{-6}$)[40]. We found no animal or functional studies of *SPATS2L* related to alcohol or other drugs.

#### Supplementary Note 9. Per-variant N in the public PAU2 files

In the public PAU2 AUD EUR file, per-variant N_eff is about 352,000 at about half of the HapMap 3 variants and about 89,000 at the other half (in AFR, about 32% of the variants have the lower N). The default LDSC N filter (N ≥ 90th percentile/1.5) keeps the high-N half (about 536,000 variants), and every AoU + PAU2 dataset inherits the pattern. For Popcorn, which models per-variant N, the filter restricts PAU2 and meta-analysis pairs to about 240,000 variants: the PAU2 EUR–AFR AUD genetic-effect correlation was 0.98 (0.11) with the filter and 0.82 (0.07) without it (426,153 variants); for the EUR and AFR meta-analyses, 0.96 (0.09) and 0.78 (0.06). We report Popcorn estimates without the filter (Supplementary Table 7); LDSC $h^2$ and $r_g$ keep the default filter.

---

### Supplementary Figures

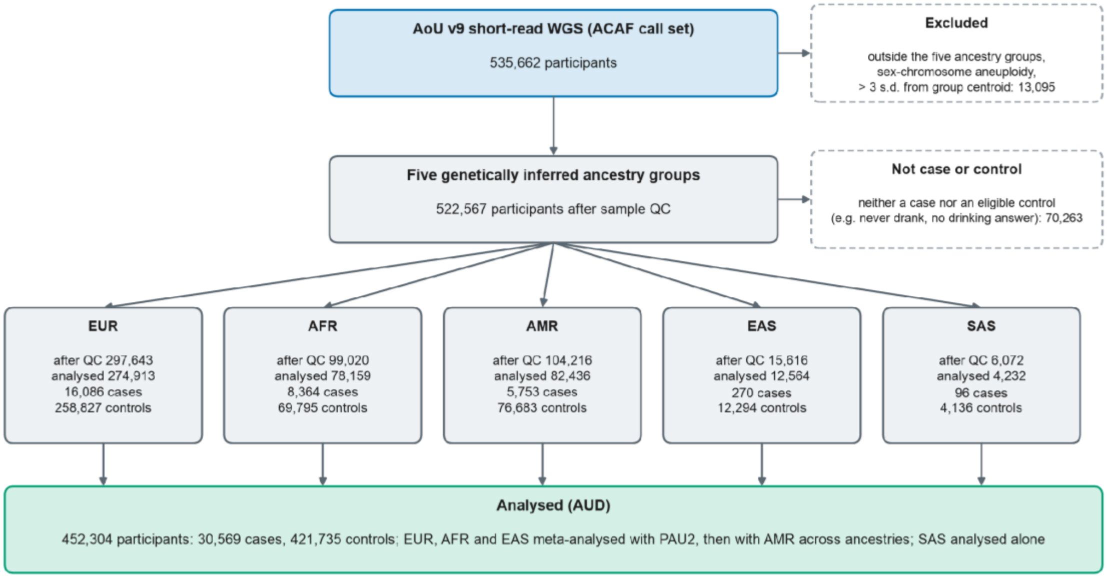



**Supplementary Fig. 1 | Sample flow.** From the AoU v9 short-read WGS release to the participants analysed for AUD, by ancestry group. Participants outside the five analysed ancestry groups, with sex-chromosome aneuploidy or more than 3 s.d. from their group centroid were excluded in one step. Not case or control: participants who were neither cases nor eligible controls. Only counts of at least 20 are shown.

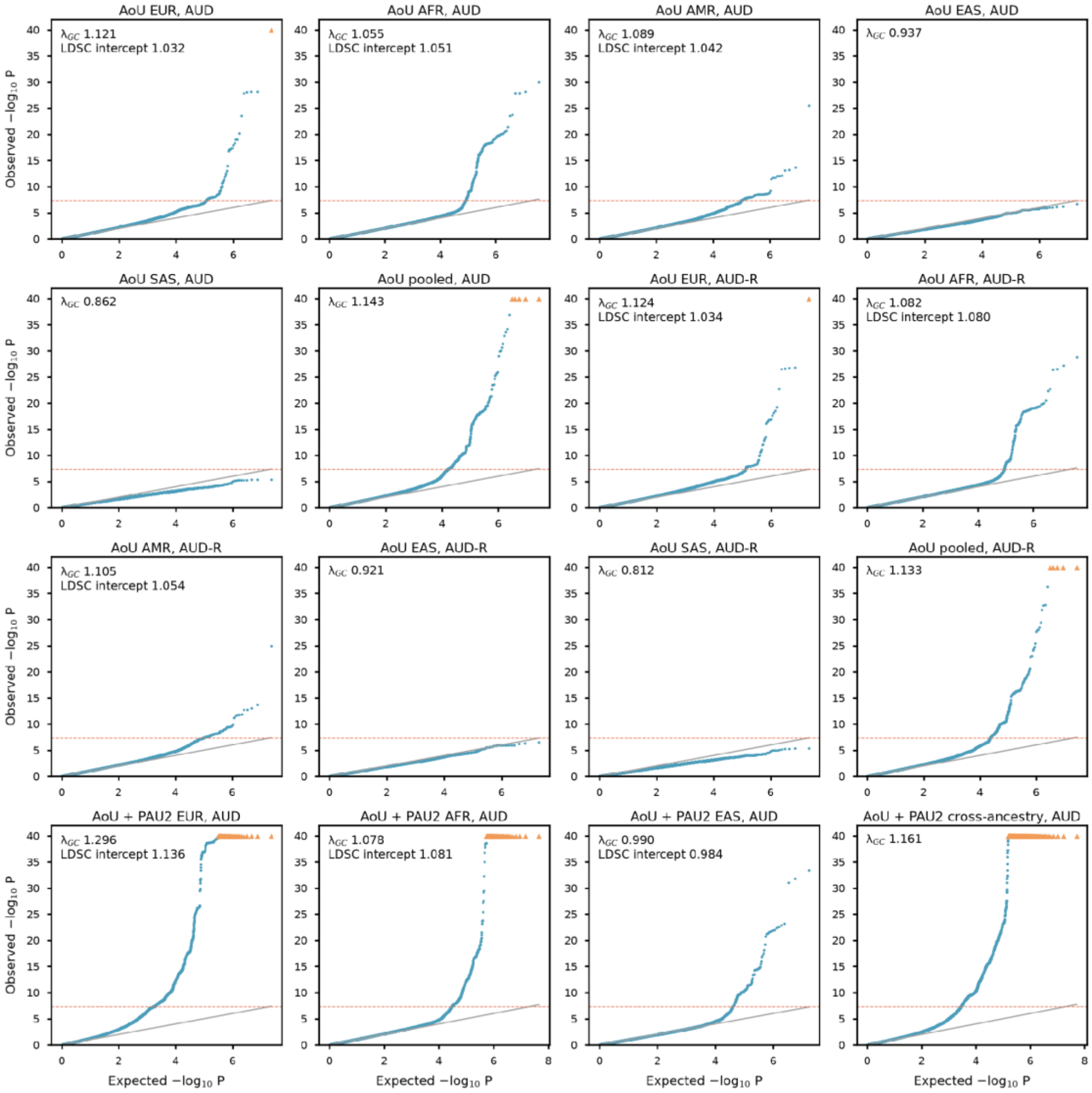


**Supplementary Fig. 2 | Quantile–quantile plots.** AoU GWAS of AUD and AUD-R in each ancestry group and in the pooled sample, and the AoU + PAU2 AUD meta-analyses (EUR, AFR, EAS, cross-ancestry; before correction for the correlation between AoU and PAU2 statistics). $\lambda_{GC}$ over all tested variants (MAF ≥ 1%; values on HapMap 3 variants are in Supplementary Table 3); LDSC intercept with AoU LD scores where LDSC is interpreted. Dashed line, $P = 5 \times 10^{-8}$; triangles, $-\log_{10} P > 40$ drawn at 40.

**AUD, All of Us EAS (270 cases, 12,294 controls)**

*REGENIE; lambda 0.93*

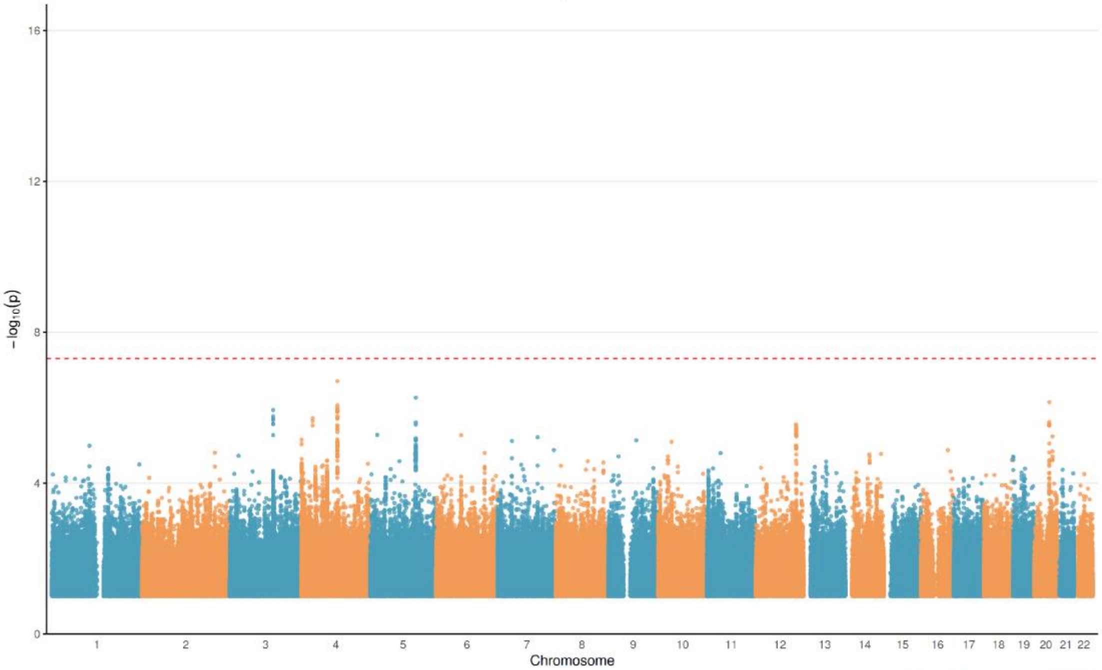



Dashed line: p = 5e-8. Positions: hg38.

**AUD, All of Us SAS (96 cases, 4,136 controls)**

*REGENIE; lambda 0.86*

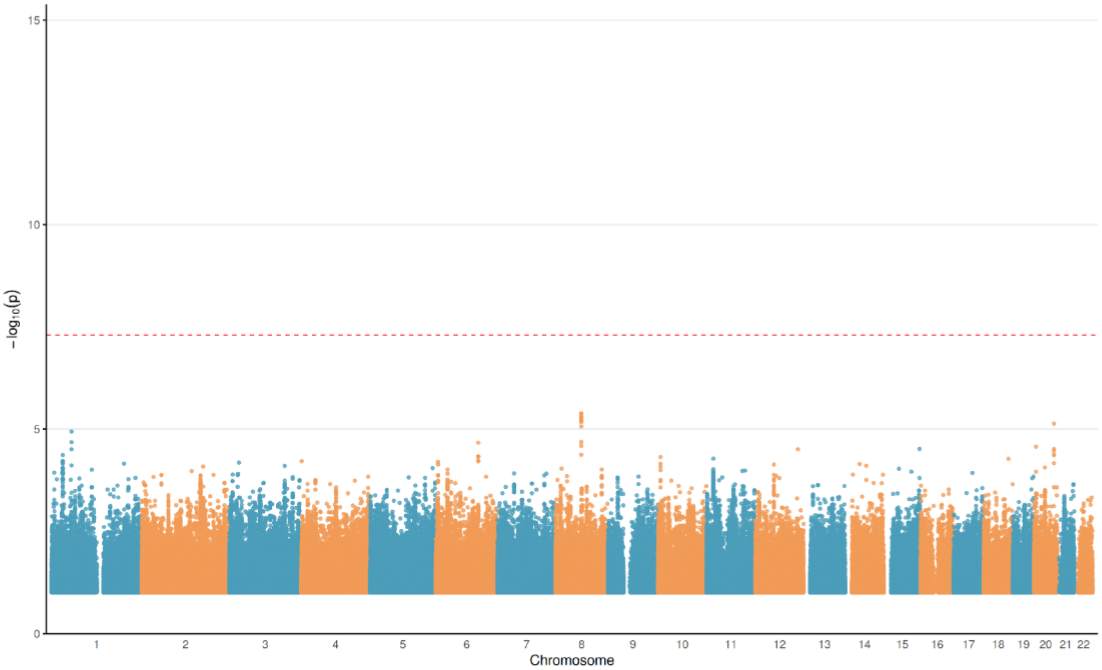



Dashed line: p = 5e-8. Positions: hg38.

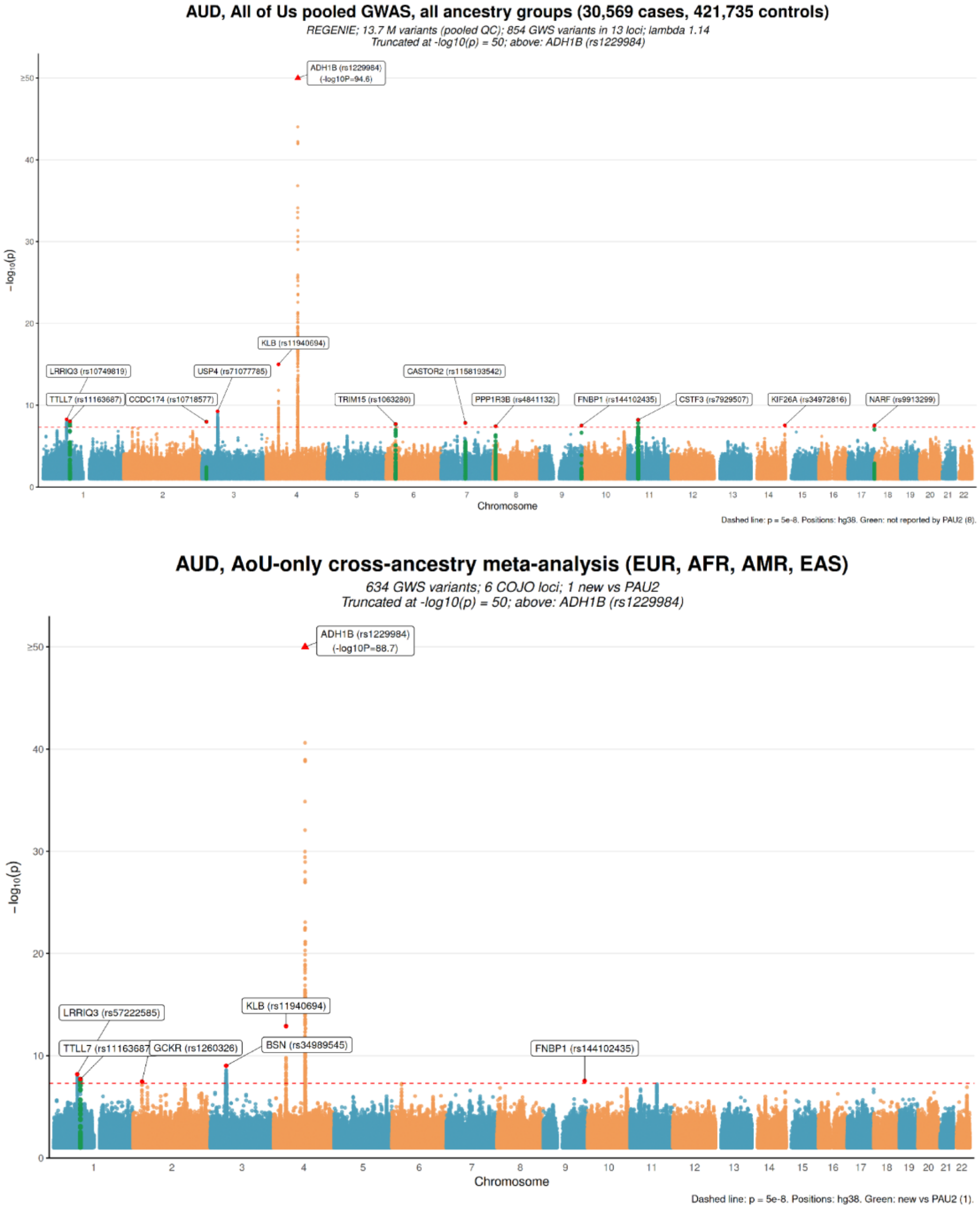


**Supplementary Fig. 3 | Manhattan plots of AoU analyses not shown in Fig. 2.** EAS, SAS, pooled GWAS and AoU-only cross-ancestry meta-analysis (EUR, AFR, AMR, EAS).

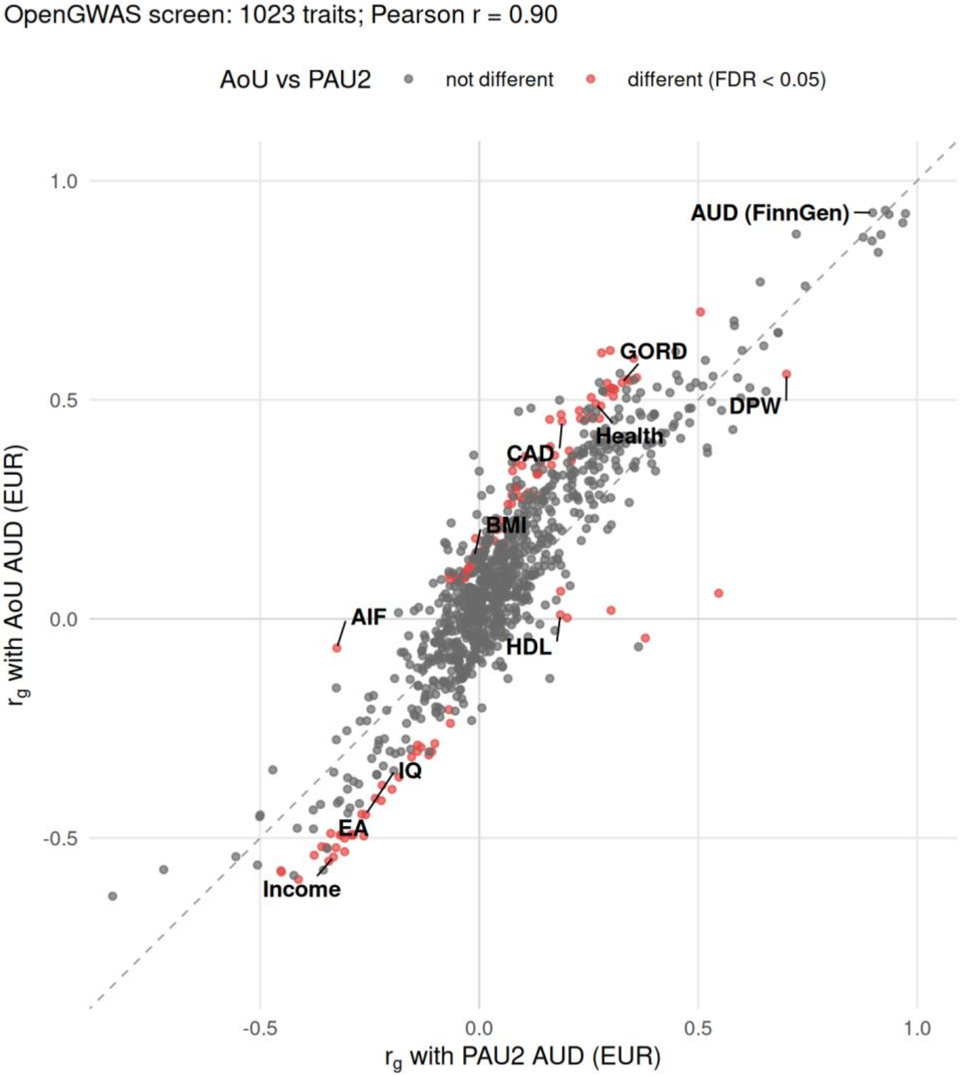

OpenGWAS screen: 1023 traits; Pearson r = 0.90
AoU vs PAU2
not different
different (FDR < 0.05)
$r_g$ with AoU AUD (EUR)
1.0
0.5
0.0
-0.5
AUD (FinnGen)
GORD
DPW
Health
CAD
BMI
AIF
HDL
IQ
EA
Income
-0.5
0.0
0.5
1.0
$r_g$ with PAU2 AUD (EUR)

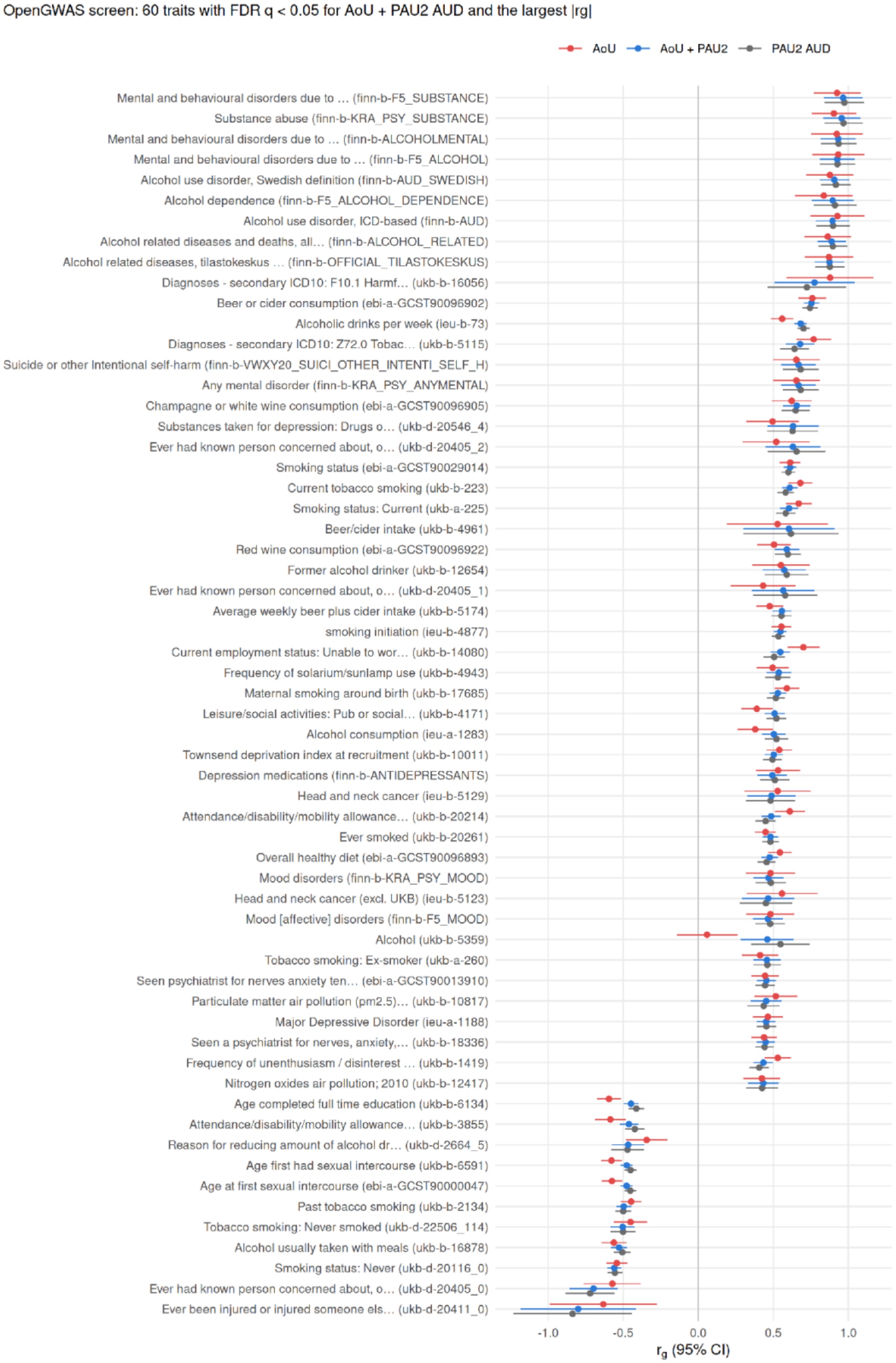


**Supplementary Fig. 4 | Genetic correlations with other traits. a**, $r_g$ of AoU AUD against $r_g$ of PAU2 AUD for the 1,023 traits of the OpenGWAS screen with interpretable estimates;

red, traits whose two correlations differ (FDR < 0.05); dashed line, identity. Labelled traits: AUD (FinnGen), alcohol use disorder (FinnGen ICD-based); DPW, alcoholic drinks per week; AIF, alcohol intake frequency; GORD, gastro-oesophageal reflux disease; Health, overall health rating; CAD, coronary artery disease; EA, years of schooling; IQ, intelligence; Income, household income; HDL, HDL cholesterol; BMI, body mass index. **b**, The 60 traits of the OpenGWAS screen with FDR q < 0.05 for the AoU + PAU2 meta-analysis and the largest $|r_g|$, with the $r_g$ (95% CI) of AoU AUD, the meta-analysis and PAU2 AUD; OpenGWAS identifiers in brackets. All traits are in Supplementary Table 9.

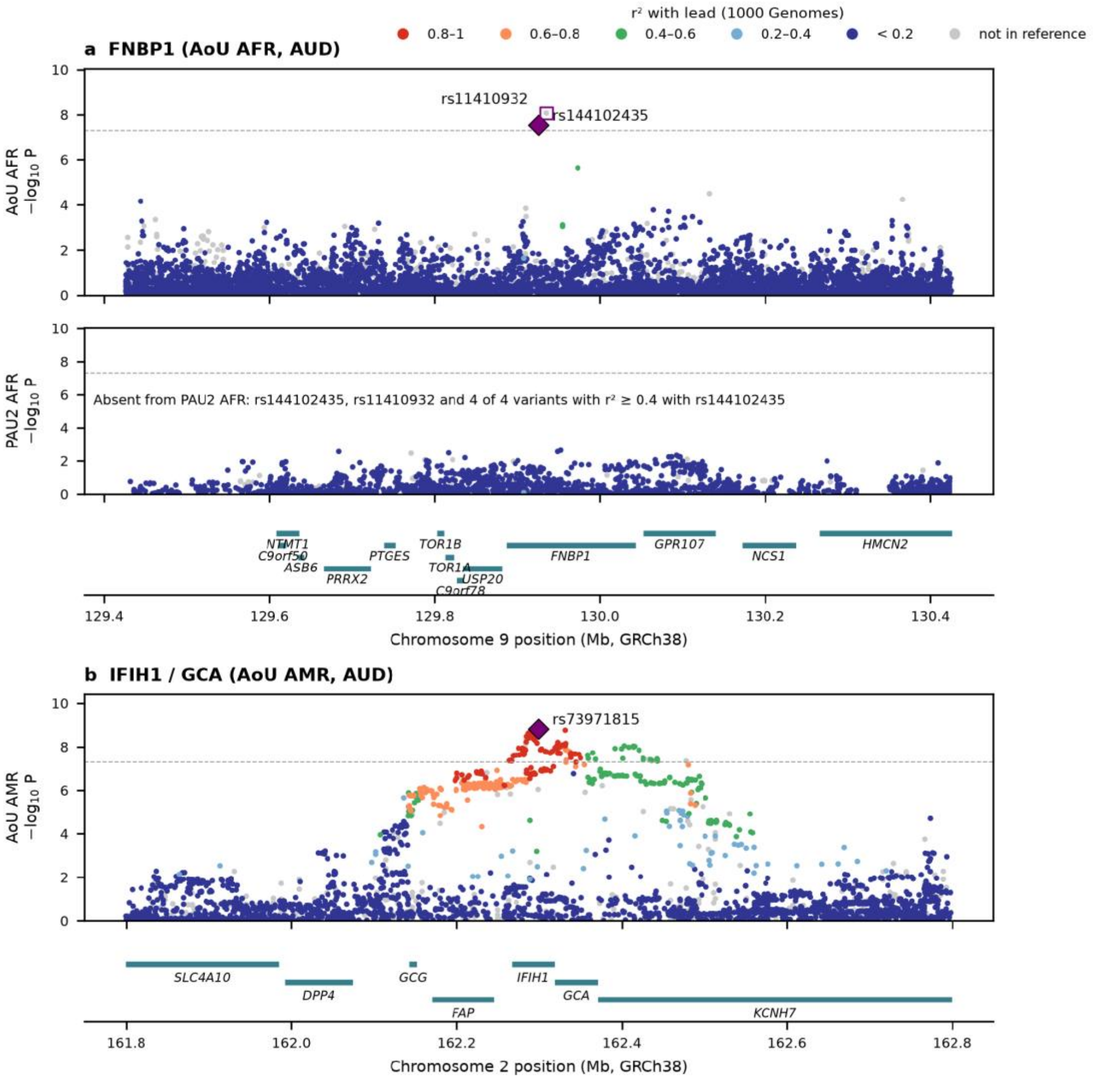


**Supplementary Fig. 5 | Regional plots of the AoU-only signals.** **a**, *FNBP1* in AoU AFR (top) and PAU2 AFR at the same variants (bottom); **b**, *IFIH1*/*GCA* in AoU AMR. $-\log_{10}$ P against position (lead ± 500 kb), coloured by $r^2$ with the lead (diamond) in 1000 Genomes AFR or AMR; grey, variant not in the reference (including the deletion rs11410932, square). Gene track, protein-coding genes (GENCODE v39). Dashed line, $P = 5 \times 10^{-8}$.

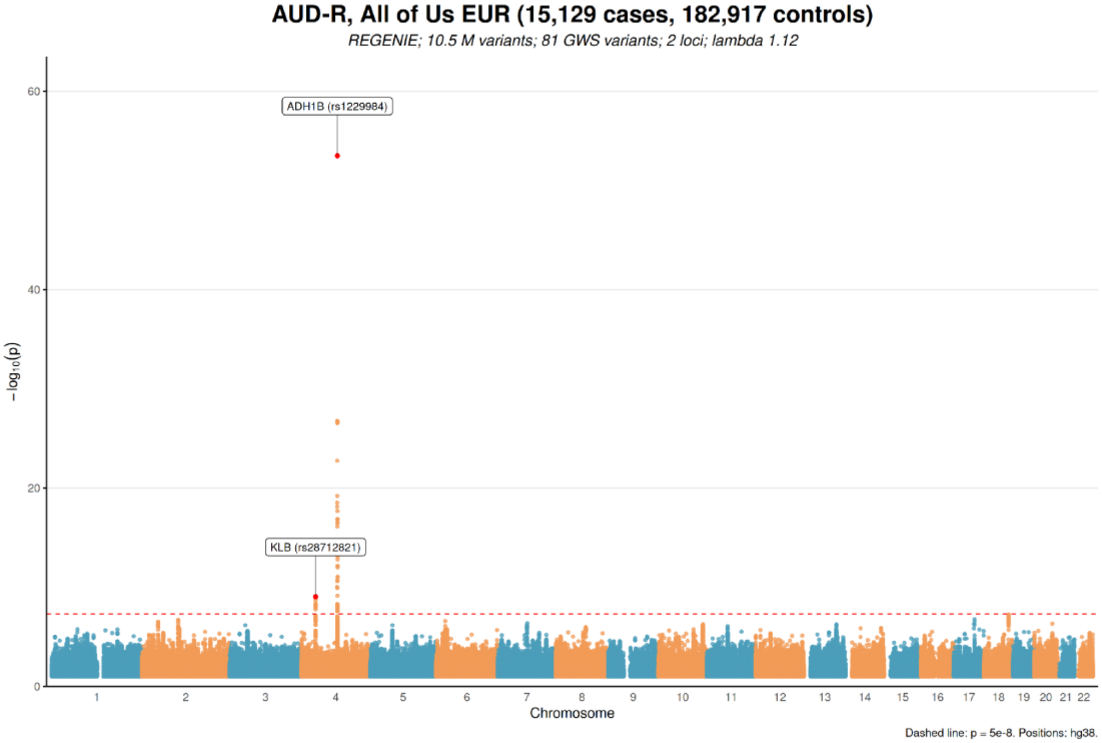

AUD-R, All of Us EUR (15,129 cases, 182,917 controls)
REGENIE; 10.5 M variants; 81 GWS variants; 2 loci; lambda 1.12
$-\log_{10}(p)$
60
40
20
0
ADH1B (rs1229984)
KLB (rs28712821)
1 2 3 4 5 6 7 8 9 10 11 12 13 14 15 16 17 18 19 20 21 22
Chromosome
Dashed line: p = 5e-8. Positions: hg38.


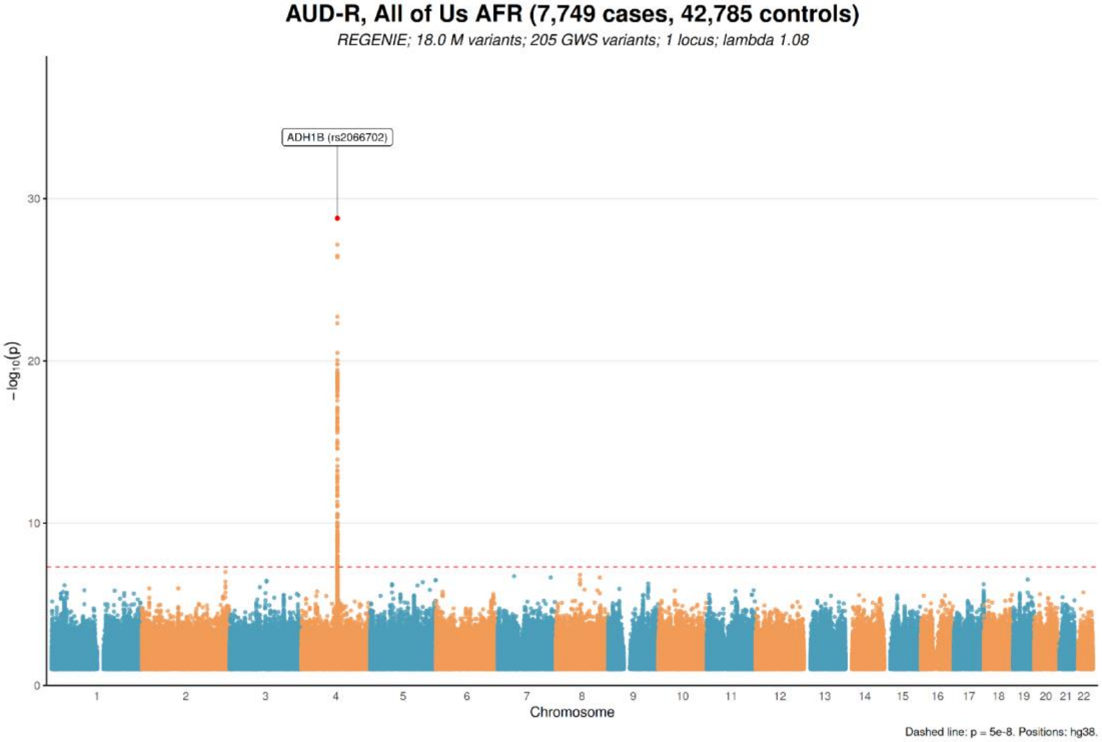

AUD-R, All of Us AFR (7,749 cases, 42,785 controls)
REGENIE; 18.0 M variants; 205 GWS variants; 1 locus; lambda 1.08
$-\log_{10}(p)$
30
20
10
0
ADH1B (rs2066702)
1 2 3 4 5 6 7 8 9 10 11 12 13 14 15 16 17 18 19 20 21 22
Chromosome
Dashed line: p = 5e-8. Positions: hg38.

#### AUD-R, All of Us AMR (4,815 cases, 41,518 controls)

*REGENIE; 11.9 M variants; 127 GWS variants; 2 loci; lambda 1.10*

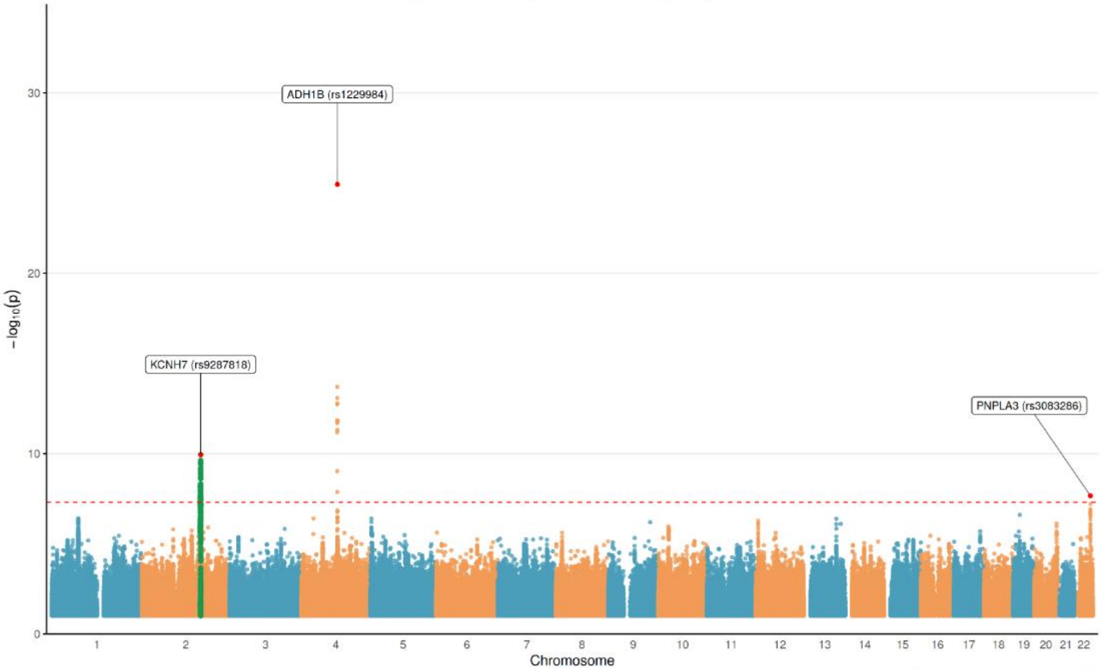


Dashed line: p = 5e-8. Positions: hg38. Green: not reported by PAU2 (1).

#### AUD-R, AoU + PAU2 EUR meta-analysis, corrected

*5,930 GWS variants after correction; 91 loci; 15 new vs PAU2; y capped at 50*
*Truncated at -log10(p) = 50; above: ADH1B (rs1229984)*

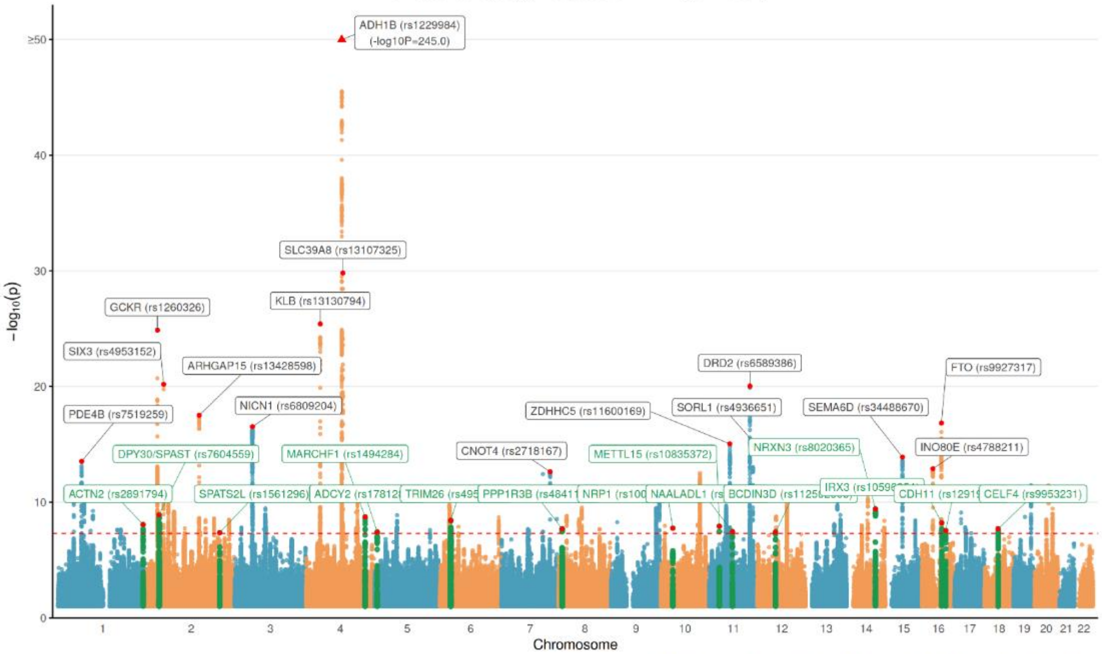


Dashed line: p = 5e-8. Positions: hg38. Green: new vs PAU2 (significant after correction) (15).

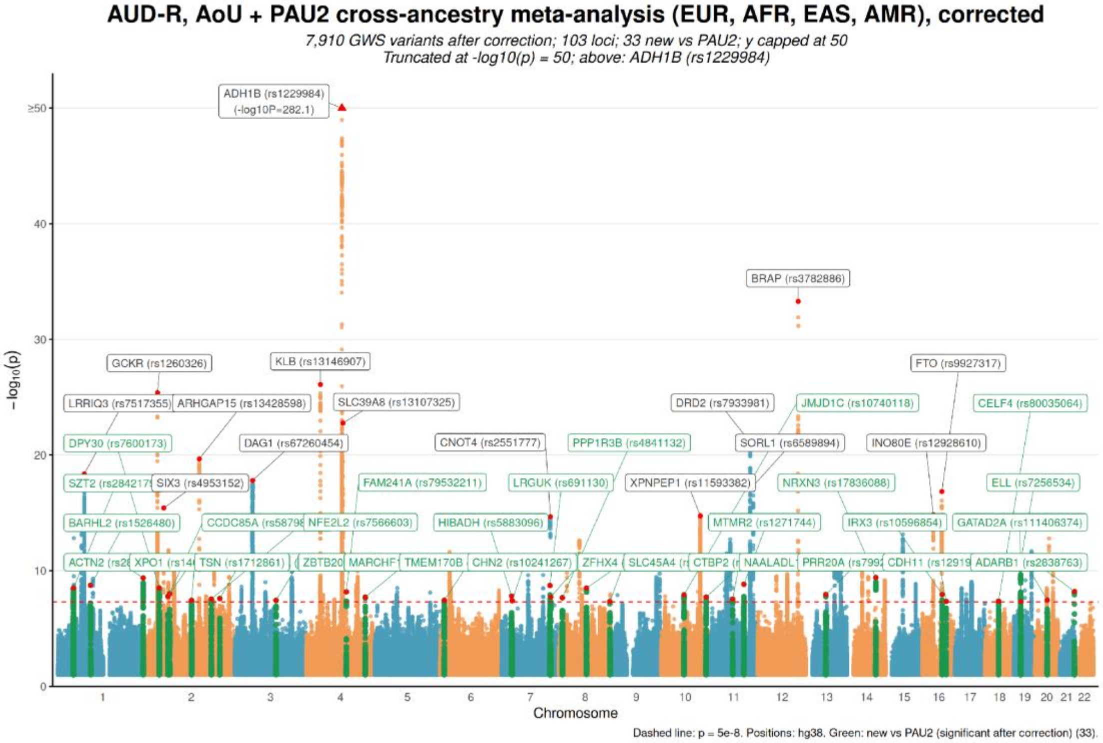


**Supplementary Fig. 6 | Manhattan plots of AUD-R.** AoU EUR, AFR and AMR, and the AoU + PAU2 EUR and cross-ancestry meta-analyses (corrected for the correlation between AoU and PAU2 statistics; green, loci not reported by PAU2 that are significant after correction).

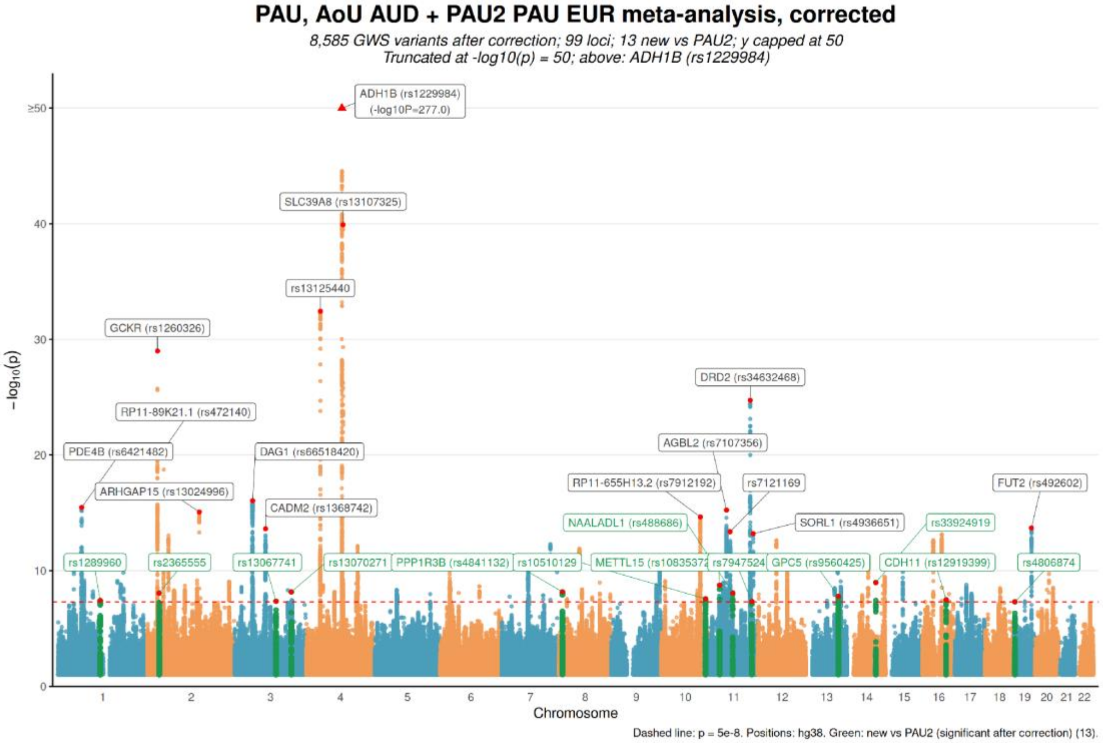

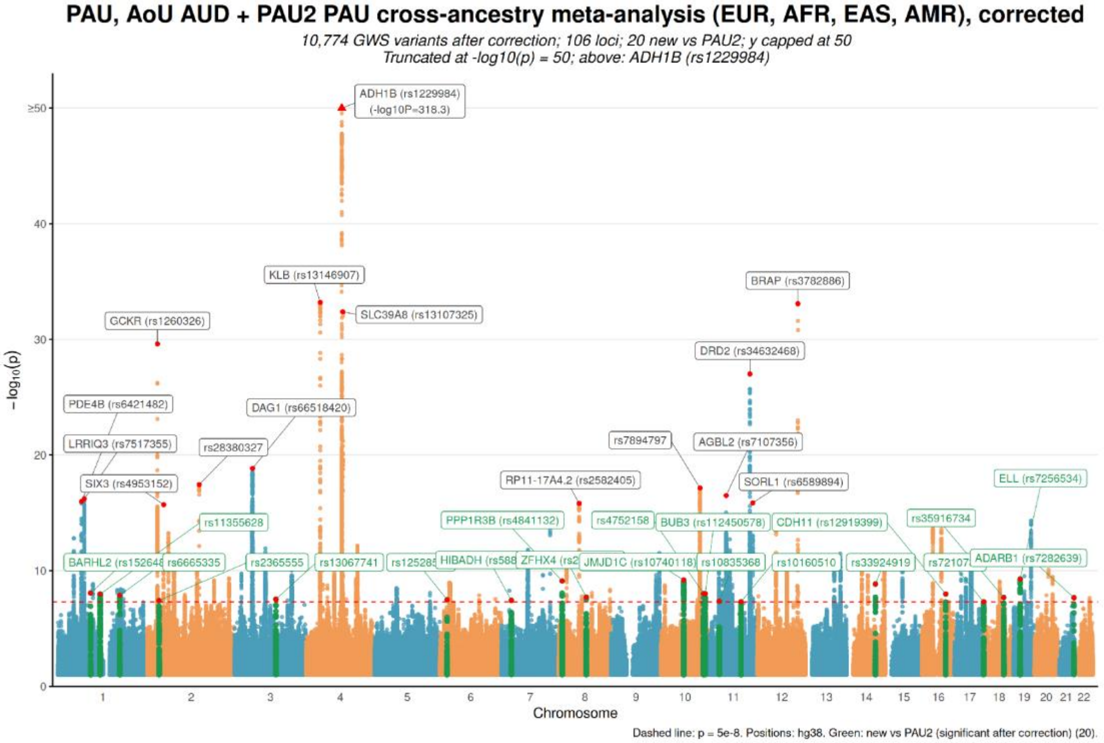


**Supplementary Fig. 7 | Manhattan plots of the AoU AUD + PAU2 PAU meta-analyses.** EUR and cross-ancestry, corrected for the correlation between AoU and PAU2 statistics; green, loci not reported by PAU2 that are significant after correction.

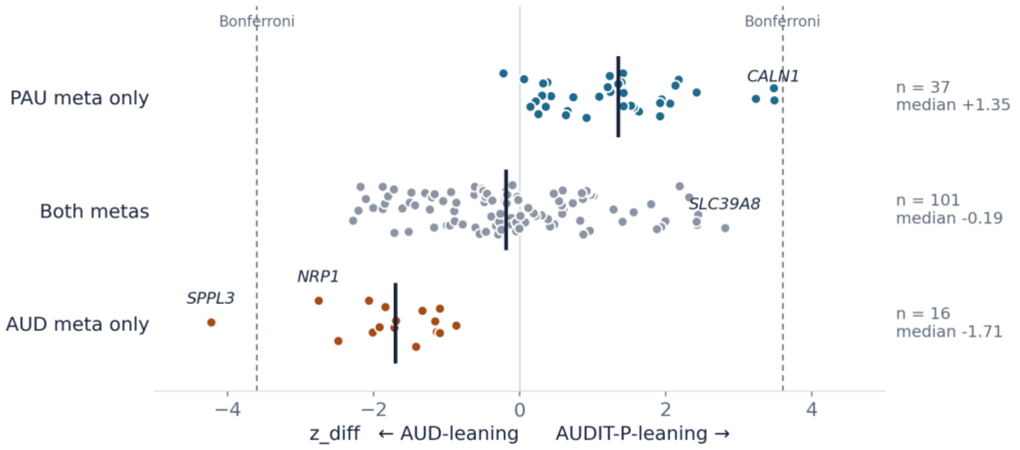


**Supplementary Fig. 8 | AUD versus AUDIT-P at the lead variants.** Each point is a lead variant of the EUR meta-analysis of AoU with PAU2 AUD or with PAU2 PAU. Points are grouped by whether the locus was genome-wide significant in the AUD meta-analysis only, in both, or in the PAU meta-analysis only. zdiff compares the AUDIT-P effect with the effect expected from AUD ($k \times$ the AUD effect; $k = 0.548$). Negative values mean a weaker AUDIT-P effect than expected, and positive values a stronger one. Vertical bars, medians. Dashed lines, Bonferroni threshold ($P = 0.05/154$).

**AUD: cross-ancestry gene tests (EUR + AFR + AMR + EAS)**

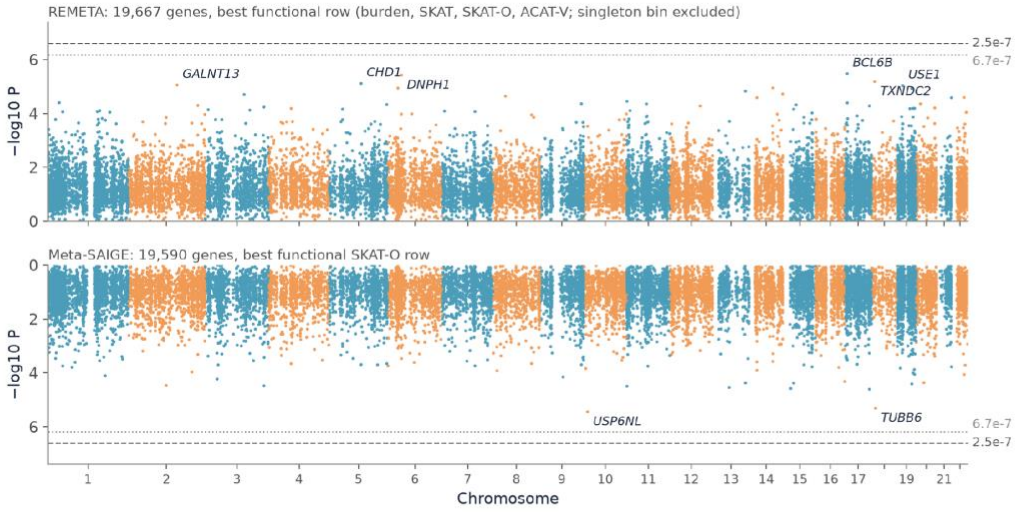


**AUD: calibration (λ = median $\chi^2$ ratio)**

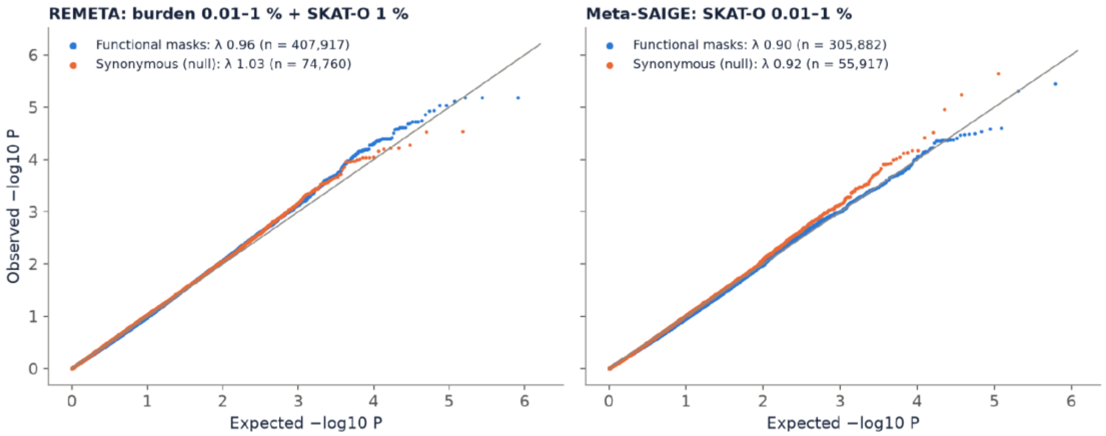


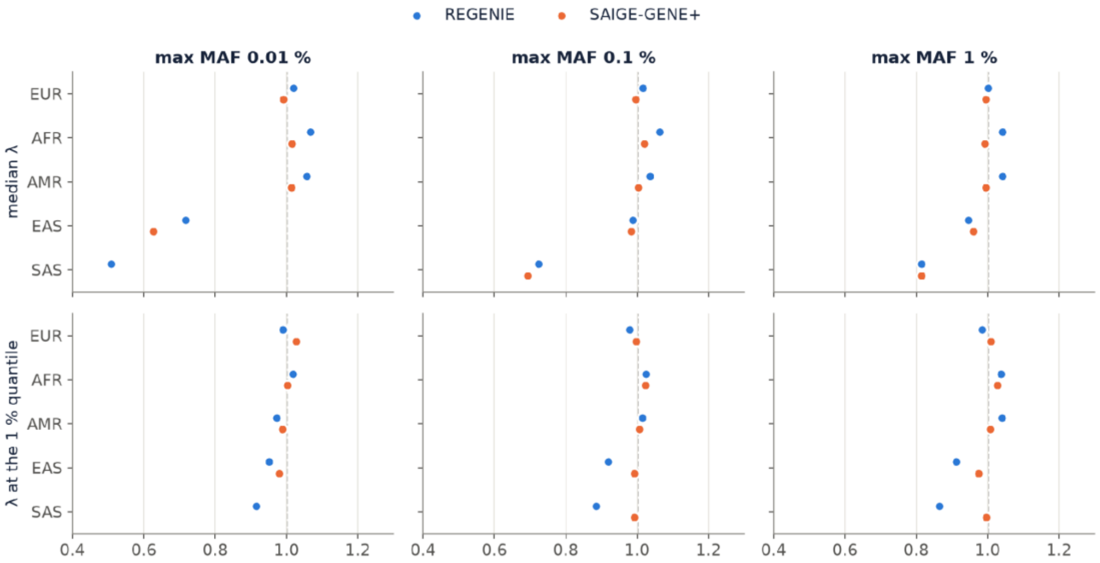

**Supplementary Fig. 9 | Rare-variant gene-based tests.** **a**, Cross-ancestry meta-analysis of EUR, AFR, AMR and EAS: best functional-mask P per gene for REMETA (top) and Meta-SAIGE (bottom, mirrored); dashed line, $2.5 \times 10^{-7}$ (joint tests); dotted line, $6.7 \times 10^{-7}$ (burden). **b**, Quantile–quantile plots of the two methods, functional and synonymous masks. **c**, Synonymous-mask $\lambda$ by group, program, test and frequency bin within groups. Chromosomes alternate blue (odd) and orange (even). Each variant–gene pair had one label, in the priority order predicted loss of function, SpliceAI > 0.5, missense with REVEL > 0.5, other missense, in-frame indel and synonymous. Masks were each class, synonymous, and the union of the first three classes, in frequency bins of singletons, $10^{-4}$, $10^{-3}$ and $10^{-2}$. Within groups, REGENIE ran Firth-corrected burden, SKAT, SKAT-O, ACAT-V and ACAT-O tests. SAIGE-GENE+ used a sparse-GRM logistic mixed model with the saddlepoint approximation, Beta(1, 25) weights and collapsing of variants with minor-allele count $\leq 10$. REMETA meta-analysed burden tests in all bins and SKAT, SKAT-O and ACAT-V in the 1% bin. Meta-SAIGE meta-analysed SKAT-O in the $10^{-4}$–$10^{-2}$ bins.

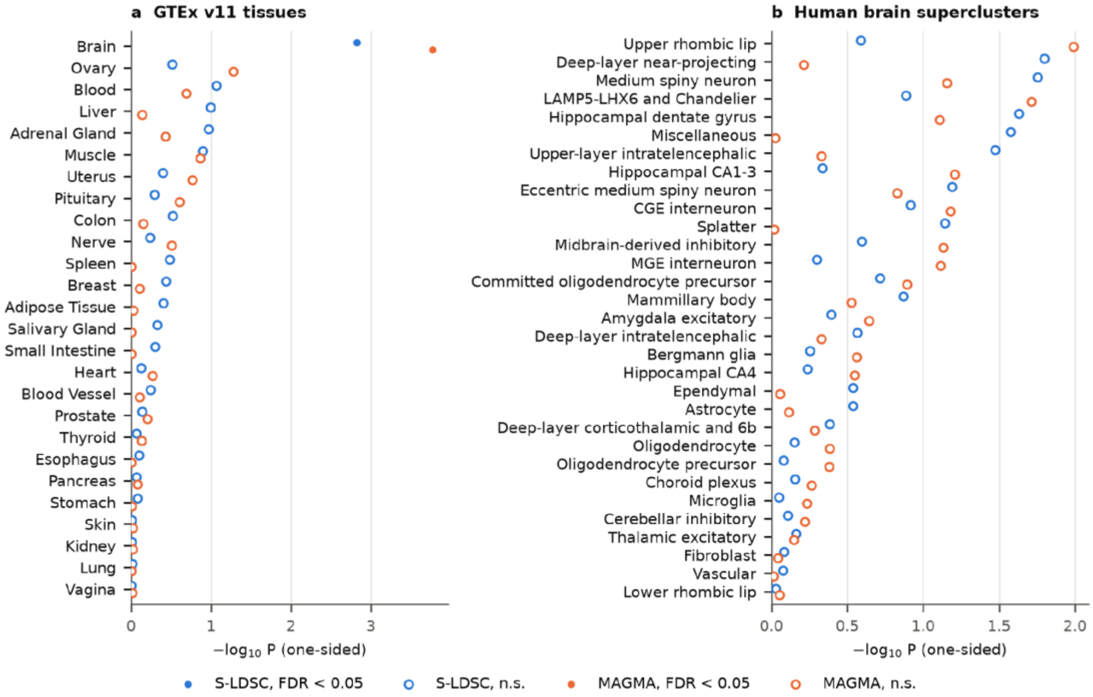

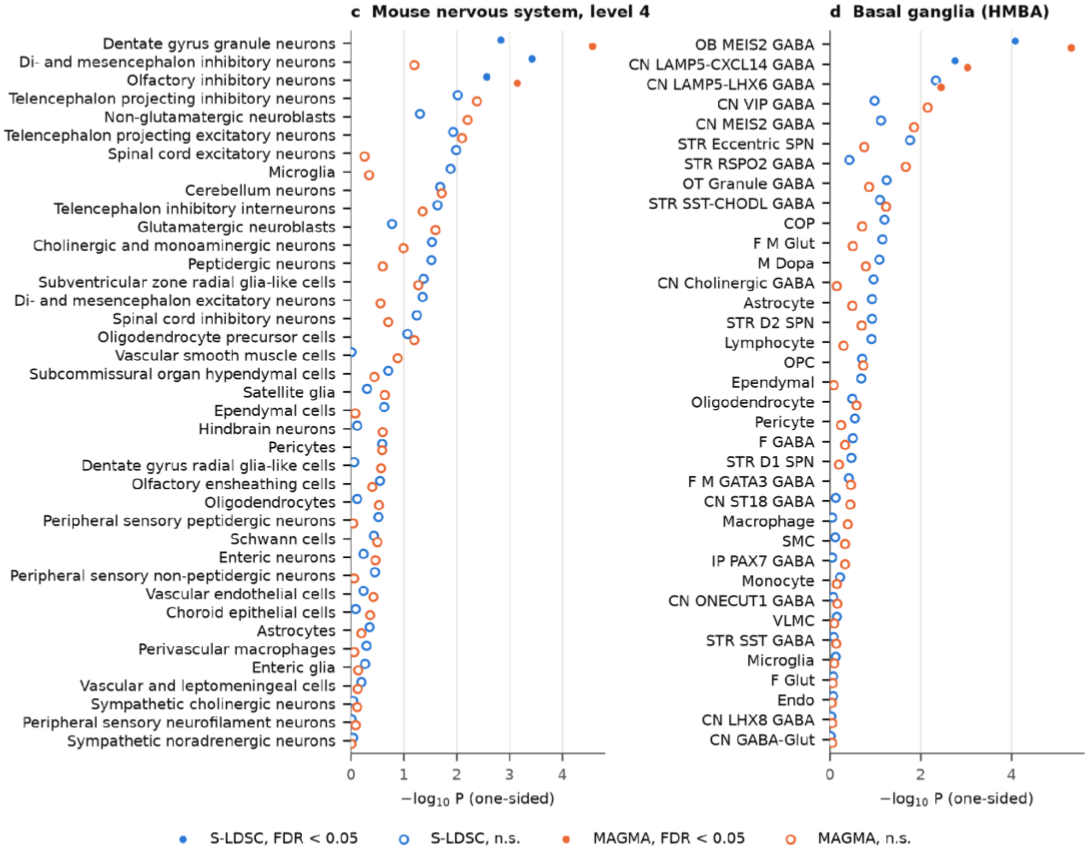

c Mouse nervous system, level 4
Dentate gyrus granule neurons
Di- and mesencephalon inhibitory neurons
Olfactory inhibitory neurons
Telencephalon projecting inhibitory neurons
Non-glutamatergic neuroblasts
Telencephalon projecting excitatory neurons
Spinal cord excitatory neurons
Microglia
Cerebellum neurons
Telencephalon inhibitory interneurons
Glutamatergic neuroblasts
Cholinergic and monoaminergic neurons
Peptidergic neurons
Subventricular zone radial glia-like cells
Di- and mesencephalon excitatory neurons
Spinal cord inhibitory neurons
Oligodendrocyte precursor cells
Vascular smooth muscle cells
Subcommissural organ hypendymal cells
Satellite glia
Ependymal cells
Hindbrain neurons
Pericytes
Dentate gyrus radial glia-like cells
Olfactory ensheathing cells
Oligodendrocytes
Peripheral sensory peptidergic neurons
Schwann cells
Enteric neurons
Peripheral sensory non-peptidergic neurons
Vascular endothelial cells
Choroid epithelial cells
Astrocytes
Perivascular macrophages
Enteric glia
Vascular and leptomeningeal cells
Sympathetic cholinergic neurons
Peripheral sensory neurofilament neurons
Sympathetic noradrenergic neurons
0 1 2 3 4
$-\log_{10}$ P (one-sided)
d Basal ganglia (HMBA)
OB MEIS2 GABA
CN LAMP5-CXCL14 GABA
CN LAMP5-LHX6 GABA
CN VIP GABA
CN MEIS2 GABA
STR Eccentric SPN
STR RSPO2 GABA
OT Granule GABA
STR SST-CHODL GABA
COP
F M Glut
M Dopa
CN Cholinergic GABA
Astrocyte
STR D2 SPN
Lymphocyte
OPC
Ependymal
Oligodendrocyte
Pericyte
F GABA
STR D1 SPN
F M GATA3 GABA
CN ST18 GABA
Macrophage
SMC
IP PAX7 GABA
Monocyte
CN ONECUT1 GABA
VLMC
STR SST GABA
Microglia
F Glut
Endo
CN LHX8 GABA
CN GABA-Glut
0 2 4
$-\log_{10}$ P (one-sided)
S-LDSC, FDR < 0.05
S-LDSC, n.s.
MAGMA, FDR < 0.05
MAGMA, n.s.

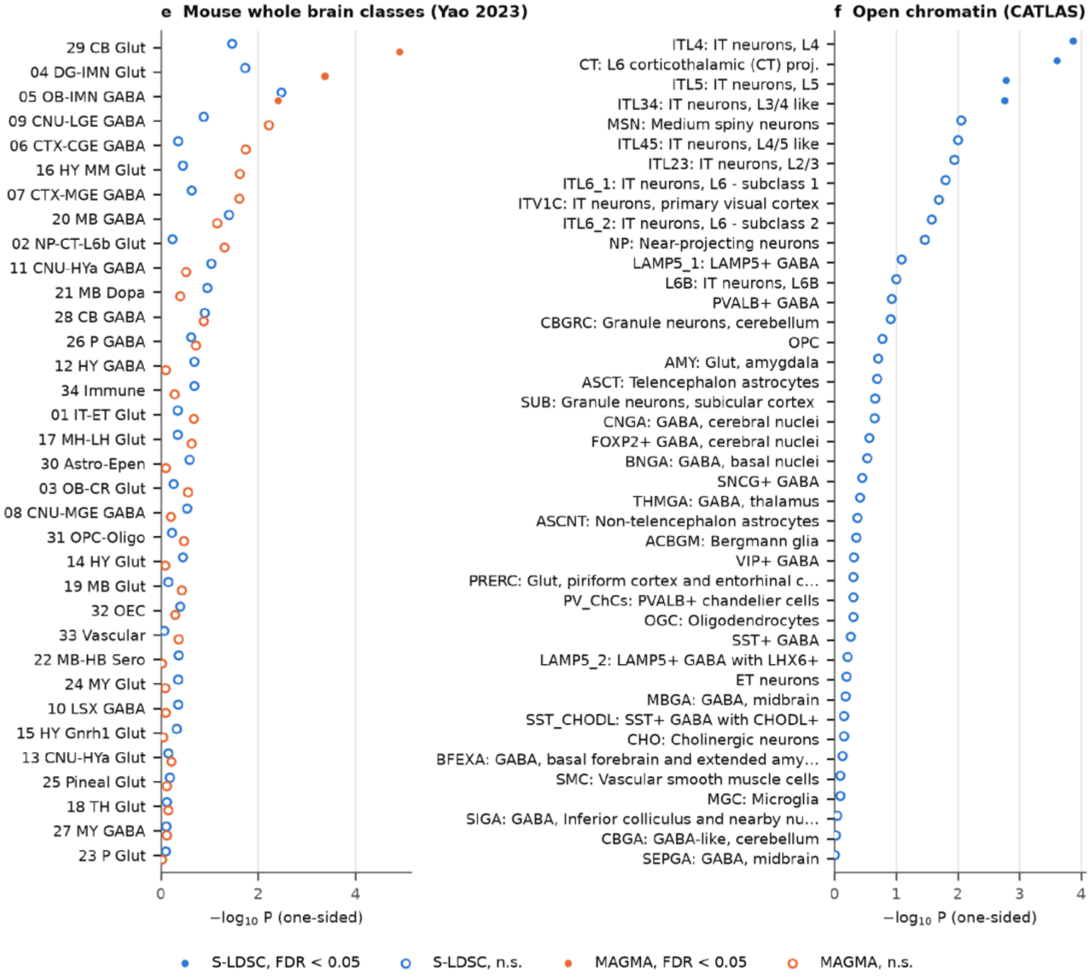


**Supplementary Fig. 10 | Tissue and cell-type enrichment of AUD heritability.** AoU + PAU2 EUR meta-analysis; one-sided $-\log_{10} P$ of stratified LDSC (blue) and MAGMA gene-set analysis (orange) for the 10% most specific genes of each tissue or cell type; filled symbols, FDR $q < 0.05$ within the dataset and method. **a**, GTEx v11 tissues. **b**, Human brain superclusters[41]. **c**, Mouse nervous system, level 4[42]. **d**, Human basal ganglia subclasses (Allen HMBA). **e**, Mouse whole-brain classes[43]. **f**, Open chromatin of human brain cell subclasses (CATLAS; stratified LDSC only, conditioned on all brain candidate cis-regulatory elements).

---

### Supplementary Tables

All Supplementary Tables are in one Excel workbook.

| No. | Title |
| --- | --- |
| 1 | Codes and concepts defining AUD and controls |
| 2 | Participants analysed by ancestry group and phenotype |

| No. | Title |
| --- | --- |
| 3 | Test-statistic inflation and SNP-heritability (LDSC) |
| 4 | Independent loci of every analysis |
| 5 | PAU2 lead variants in All of Us |
| 6 | Genetic correlations between AUD datasets (LDSC) |
| 7 | Cross-ancestry genetic correlations (Popcorn) |
| 8 | Genetic correlations with PAU2’s comparison traits |
| 9 | Genetic correlations with traits from the OpenGWAS screen |
| 10 | Cross-ancestry loci with and without AoU SAS or AoU AMR |
| 11 | Meta-analyses and post-meta-analysis quality control |
| 12 | Loci not reported by PAU2 |
| 13 | LD-linked published associations (LDtrait) by lead variant and trait tier |
| 14 | AUD versus AUD-R loci |
| 15 | Locus leads with and without correction for the AoU–PAU2 cross-trait intercept |
| 16 | Loci of the AoU AUD + PAU2 PAU meta-analyses |
| 17 | Fine-mapped credible sets (AoU + PAU2 meta-analyses; each AoU GWAS alone) |
| 18 | Cross-ancestry fine-mapped credible sets (SuSiEx, exploratory) |
| 19 | Gene prioritisation |
| 20 | Genes from TWAS, PWAS and SMR |
| 21 | Tissue and cell-type enrichment |
| 22 | Pathway and synaptic gene-set enrichment |
| 23 | Drug-target gene-set enrichment |
| 24 | Polygenic score prediction in All of Us |
| 25 | Software, reference data and QTL resources |

---
